# ECG-Flow-HF as a Scalable Marker of Response to Blood-Pressure Lowering for Heart Failure Prevention: A Post-Hoc Analysis of the SPRINT and ACCORD-BP Trials

**DOI:** 10.64898/2026.12.19.26370952

**Authors:** Seyed Reza Mirjalili, Zahra Heidari Meybodi, Rajiv Sankaranarayanan, Gregory Y.H Lip

## Abstract

**Background:** Heart failure (HF) risk estimation guides screening and preventive treatment, but response is judged only by risk-factor targets such as blood pressure (BP), not by HF risk. PREVENT-HF gives a single pretreatment estimate, and natriuretic peptides and imaging are rarely repeated. We tested whether BP lowering modifies AI-ECG-estimated HF risk (ECG-Flow-HF) and whether its change predicts HF.

**Method:** ECG-Flow-HF, developed on >1 million ECGs, was applied to serial ECGs in two randomized trials of intensive versus standard BP lowering: SPRINT (n=9,040; 35.5% women) and ACCORD-BP (n=4,078; 47.6% women; type 2 diabetes). We estimated the 2-year treatment effect on the score, related its change to HF, and compared it with changes in established markers. Estimates were meta-analyzed.

**Results:** ECG-Flow-HF risk rose in both arms, but more slowly with intensive treatment (pooled-2-year difference −0.072 SD; 95% CI −0.097 to −0.046). Each 1-SD rise predicted HF (HR 1.88; 1.46–2.43), independent of baseline score, BP, PREVENT-HF, ECG left ventricular hypertrophy and, in SPRINT, NT-proBNP and troponin. Each 1-percentage-point fall in predicted risk corresponded to 7% (4–9%) lower HF risk. Changes in BP, PREVENT-HF, eGFR and Cornell voltage did not predict HF (HRs 0.83–1.30) and added less prognostic information than ECG-Flow-HF change (C-statistic gain differences 0.031–0.035). In SPRINT, NT-proBNP and troponin changes performed comparably.

**Conclusion:** Intensive BP lowering slowed the rise in AI-ECG-estimated HF risk, and its change predicted HF independently of established markers. Repeated AI-ECG may extend HF risk estimation from selecting patients for treatment to monitoring their response, pending prospective validation.

## Introduction

Heart failure (HF) affects approximately 6.7 million adults in the United States, and this number is projected to exceed 11 million by 2050(1). The annual cost of HF is also expected to reach approximately $142 billion(1). Once symptoms develop, cardiac structural changes are often largely irreversible; treatment can relieve symptoms and slow disease progression but rarely restores normal cardiac function(2). Preventing HF before symptoms arise is therefore a major priority(3).

Hypertension is the most common modifiable risk factor for HF and is present before HF develops in 71%–91% of patients(4,5). Lowering blood pressure (BP) is therefore a key prevention strategy; each 10-mmHg reduction in systolic blood pressure (SBP) is associated with an approximately 28% lower risk of HF events(6). Although BP lowering produces a similar relative risk reduction across baseline risk levels, patients at higher risk are more likely to avoid an event, resulting in a greater absolute benefit(7). This makes accurate risk estimation important for directing preventive care. Accordingly, current guidelines recommend using multivariable equations to estimate HF risk and reserving more resource-intensive assessments, such as natriuretic peptide testing and echocardiography, for patients at higher risk(3). These tests are not available in all centers, and using them universally may not be cost-effective. PREVENT-HF is the most recent of these risk equations and informs decisions about biomarker testing and antihypertensive treatment(8). However, it was developed for a single risk assessment in people without cardiovascular disease (CVD), rather than for repeated assessment after treatment initiation(8). Moreover, antihypertensive treatment is included as a risk factor with a positive coefficient. Consequently, starting treatment may increase predicted risk, potentially offsetting or outweighing the reduction associated with lower SBP, even when treatment has reduced the patient’s true risk. PREVENT-HF may therefore be unsuitable for assessing a patient’s response to preventive treatment.

No scalable measure is currently available to determine whether HF-preventive treatment is working(9). Natriuretic peptides and cardiac imaging can reflect cardiac stress and remodeling, but resource or staffing limitations can make them difficult to use for repeated monitoring(10). Echocardiography is operator-dependent(11), cardiac magnetic resonance imaging is costly and not widely available(12), and natriuretic peptide levels are influenced by age, obesity, treatment, and kidney function(13). The electrocardiogram (ECG) may offer a practical alternative because it is inexpensive, widely available, and already recommended for adults with hypertension(9). Regression of left ventricular hypertrophy (LVH) based on ECG during antihypertensive treatment has been associated with lower HF risk independently of BP, suggesting that ECG-detectable cardiac changes may provide a treatment-responsive marker(14). Recent studies have shown that artificial intelligence (AI) analysis of ECGs predicts HF more accurately than conventional ECG measures(15,16). Accordingly, recent scientific statements have called for AI evaluated to be evaluated alongside PREVENT in HF prevention(17). However, no study has examined whether HF risk estimates from an AI based ECG model change with treatment or whether those changes could be used to monitor the effects of HF-preventive therapy.

We therefore applied ECG-Flow-HF to serial ECGs from the Systolic Blood Pressure Intervention Trial (SPRINT)(18) and the BP trial of the Action to Control Cardiovascular Risk in Diabetes (ACCORD) study (ACCORD-BP)(19). ECG-Flow-HF is a deep-learning survival model developed on more than one million ECGs and externally validated in people without CVD(20), in patients with type 2 diabetes(16) and in patients with atherosclerotic cardiovascular disease (ASCVD). In each trial, we tested whether intensive BP lowering changed the risk predicted by ECG-Flow-HF and whether this change was associated with subsequent HF. We also compared it, as a monitoring measure, with conventional ECG measures, PREVENT-HF, natriuretic peptides, and kidney markers. Finally, we pooled the results of the two trials by meta-analysis.

## Method

### Study population

This post hoc analysis used data from two multicenter randomized controlled trials (RCTs), SPRINT(18) and ACCORD-BP(19), both of which compared intensive SBP lowering to a target of <120 mmHg with standard treatment to a target of <140 mmHg.

SPRINT (NCT01206062) was an open-label RCT that enrolled 9,361 adults aged ≥50 years with SBP of 130–180 mmHg and elevated cardiovascular risk, but without diabetes or prior stroke(18,21). The intervention was stopped on August 20, 2015, after a median follow-up of 3.26 years, and was followed by an observational post-intervention period that continued through July 29, 2016(22).

ACCORD (NCT00000620) was a multicenter RCT that enrolled 10,251 adults with type 2 diabetes and high cardiovascular risk(23,24), all of whom were also randomized to intensive or standard glucose-lowering therapy. Of these, 4,733 participants with an SBP of 130–180 mmHg entered the BP trial, which continued to its planned end in June 2009, with a mean follow-up of 4.7 years(19). Both trials were approved by institutional review boards, and all participants provided written informed consent; eligibility criteria and further details are given in the **Supplementary Methods**.

Our analysis included randomized participants whose baseline ECG met the ECG-Flow-HF model’s quality-control criteria. For analyses of incident HF, participants with a history of HF at baseline or unavailable HF follow-up data were excluded. The primary treatment-effect analysis additionally required an ECG at the 2-year visit. The selection of the baseline and follow-up ECGs and their linkage to study visits are described in the **Supplementary Methods**. All participants were analyzed according to their randomized treatment group, and reporting followed the Transparent Reporting of a multivariable prediction model for Individual Prognosis Or Diagnosis, updated for AI (TRIPOD+AI) statement(25).

### ECG-Flow-HF

We applied ECG-Flow-HF, a previously developed survival-based deep-learning model that estimates incident HF risk over a 3- to 15-year horizon from ECG waveforms(20). For the present analysis, we used its 5 and 10-year risk output. The model was neither retrained nor fine-tuned, and its predictions were not recalibrated using ACCORD or SPRINT data. Model outputs were converted to calibrated absolute risk with a formula derived previously in the Multi-Ethnic Study of Atherosclerosis (MESA)(20) and applied unchanged in both trials. A detailed description of model development is available in the previous publication(20) and the **Supplementary Materials**.

We represented the ECG-Flow-HF score in three forms. First, for treatment-arm comparisons and hazard ratio (HR) analyses, we expressed the externally calibrated score on the log-hazard scale and standardized it using baseline ECGs within each trial; thus, a one-unit increase corresponded to a 1-standard deviation (SD) increase in the baseline score. Second, to aid clinical interpretation, we expressed the score as an externally calibrated absolute risk in percentage points. Third, for categorical analyses, we grouped calibrated risk as low (<5%), borderline (5 to <7.5%), intermediate (7.5 to <10%), or high (≥ 10%), in line with thresholds used in cardiovascular prevention guidelines(26,27).

### Outcome Definition

The primary outcome for assessing treatment effects was the within-participant change in ECG-Flow-HF predicted risk between baseline and year 2. The primary clinical outcome was incident HF and was used to evaluate the prognostic value of both the baseline score and its change over time. In both trials, HF events were centrally adjudicated according to prespecified criteria by committees blinded to treatment assignment(18,23); the criteria are described in the **Supplementary Methods**.

In SPRINT, the outcome was acute decompensated HF, defined as a hospitalization or emergency department visit requiring diuretic or inotropic infusion(28). The main analysis used HF events that occurred during the randomized intervention period in the final SPRINT data set; sensitivity analyses used the HF events in the data set of the 2015 primary publication(21) and all HF events through the end of the post-intervention period.

In ACCORD-BP, the outcome was fatal or nonfatal HF, defined as HF hospitalization or death due to HF, which was a prespecified secondary outcome(19).

### Statistical analysis

All analyses were conducted on a secure National Heart, Lung, and Blood Institute (NHLBI) BioData Catalyst workspace using Python version 3.11. Baseline characteristics were summarized by randomized arm in each trial. All tests were two-sided, with *p* < 0.05 considered statistically significant.

To evaluate the effect of intensive treatment, we used analysis of covariance (ANCOVA) to compare the change in ECG-Flow-HF score from baseline to year 2 between randomized groups, adjusting for the baseline score. In ACCORD-BP, the model also adjusted for glycemia-trial assignment, which was part of the randomization scheme. Treatment effects were reported in SD units, as relative differences in calibrated HF hazard, and as differences in predicted risk in percentage points. Sensitivity analyses, three approaches to missing year-2 ECGs (inverse-probability weighting, multiple imputation with a tipping-point analysis, and a worst-rank analysis), a negative control and exploratory subgroup analyses are described in the **Supplementary Methods**.

We also compared the change in ECG-Flow-HF with the change in conventional ECG measures, SBP, PREVENT-HF (and WATCH-DM, a HF risk score for type 2 diabetes, in ACCORD-BP), estimated glomerular filtration rate (eGFR), urine albumin-to-creatinine ratio (UACR), serum potassium, number of antihypertensive drug classes and, in SPRINT, N-terminal pro-B-type natriuretic peptide (NT-proBNP) and high-sensitivity troponin I (definitions in the **Supplementary Methods**). Each marker was standardized to its own baseline SD and kept in its original direction; for eGFR, an HR below 1 therefore means that a decline in eGFR was associated with a higher risk of HF. Responsiveness to treatment was summarized with the standardized response mean.

To assess the association between baseline ECG-Flow-HF score and incident HF, we used Cox proportional-hazards models to estimate the HR per 1-SD increase in score. Covariate adjustment was introduced sequentially: unadjusted; adjusted for age and sex; “common covariates” (age, sex, Black race, SBP, eGFR, prior CVD, and randomized treatment arm, with additional adjustment for glycemia-trial assignment in ACCORD-BP); adjusted for PREVENT-HF components; and further adjusted for ECG measures, UACR and, in SPRINT, cardiac biomarkers. Discrimination was evaluated using Harrell’s C statistic and compared with that of PREVENT-HF and the other markers, both individually and in combination with ECG-Flow-HF. Calibration was summarized using the observed-to-expected (O/E) ratio and calibration slope. Competing-risk models, tests of linearity and the calibration method are described in the **Supplementary Methods**.

To assess whether changes in ECG-Flow-HF scores were associated with subsequent HF, we conducted a landmark analysis at the 2-year ECG. We included only participants who were alive and HF-free at that time, and follow-up for HF began at the landmark. Cox models related the change in score (2-year minus baseline) to subsequent HF, adjusting for the baseline score and the covariate sets described above. The analysis was repeated within each arm, and interaction between score change and treatment arm was tested. Effects were reported per SD of change. We also assessed changes in risk category (higher, lower, or unchanged) and transition groups. Nested models, an alternative definition of change and time-updated models that used every ECG are described in the **Supplementary Methods**.

To assess the added value of score change, we estimated the improvement in the C statistic after adding the 2-year change, using cross-validation. For each comparator marker, the gain from adding its change was estimated in the same way. For head-to-head comparisons, both changes were added in turn to a model that contained the baseline values of both markers, and the difference in gain was estimated with bootstrap confidence intervals (CIs). Reclassification was evaluated with the categorical net reclassification improvement (NRI). We also estimated the reduction in HF associated with each 1-percentage-point reduction in predicted risk, the calibration-of-change slope and the linearity of this association (**Supplementary Methods**).

Estimates available in both trials were combined by fixed-effect inverse-variance meta-analysis. Heterogeneity was assessed with Cochran’s Q and I^2^. Because the score was standardized within each trial, treatment effects were also pooled on the calibrated log-hazard scale, which is common to both trials.

## Results

Of the 9,361 participants randomized in SPRINT and 4,733 in ACCORD-BP, 9,040 (96.6%) and 4,078 (86.2%), respectively, had an eligible baseline ECG and were included (**Figure 1**). A 2-year ECG was available for 7,408 SPRINT participants (intensive, 3,728; standard, 3,680) and 3,408 ACCORD-BP participants (intensive, 1,669; standard, 1,739); most missing 2-year ECGs were in participants who were alive and in follow-up but had no recording. ECG availability at each time point is shown in **Supplementary Table S1**. Participants without a 2-year ECG differed little from those included (absolute standardized mean differences ≤ 0.23), although their baseline predicted risk was slightly higher (**Supplementary Tables S2 and S3**). After exclusion of participants with HF at baseline (SPRINT, 309; ACCORD-BP, 164), the median follow-up for HF from randomization was 3.21 (interquartile range [IQR] 2.73-3.74) years in SPRINT and 4.96 (IQR 4.05-5.66) years in ACCORD-BP.

**Figure 1.**
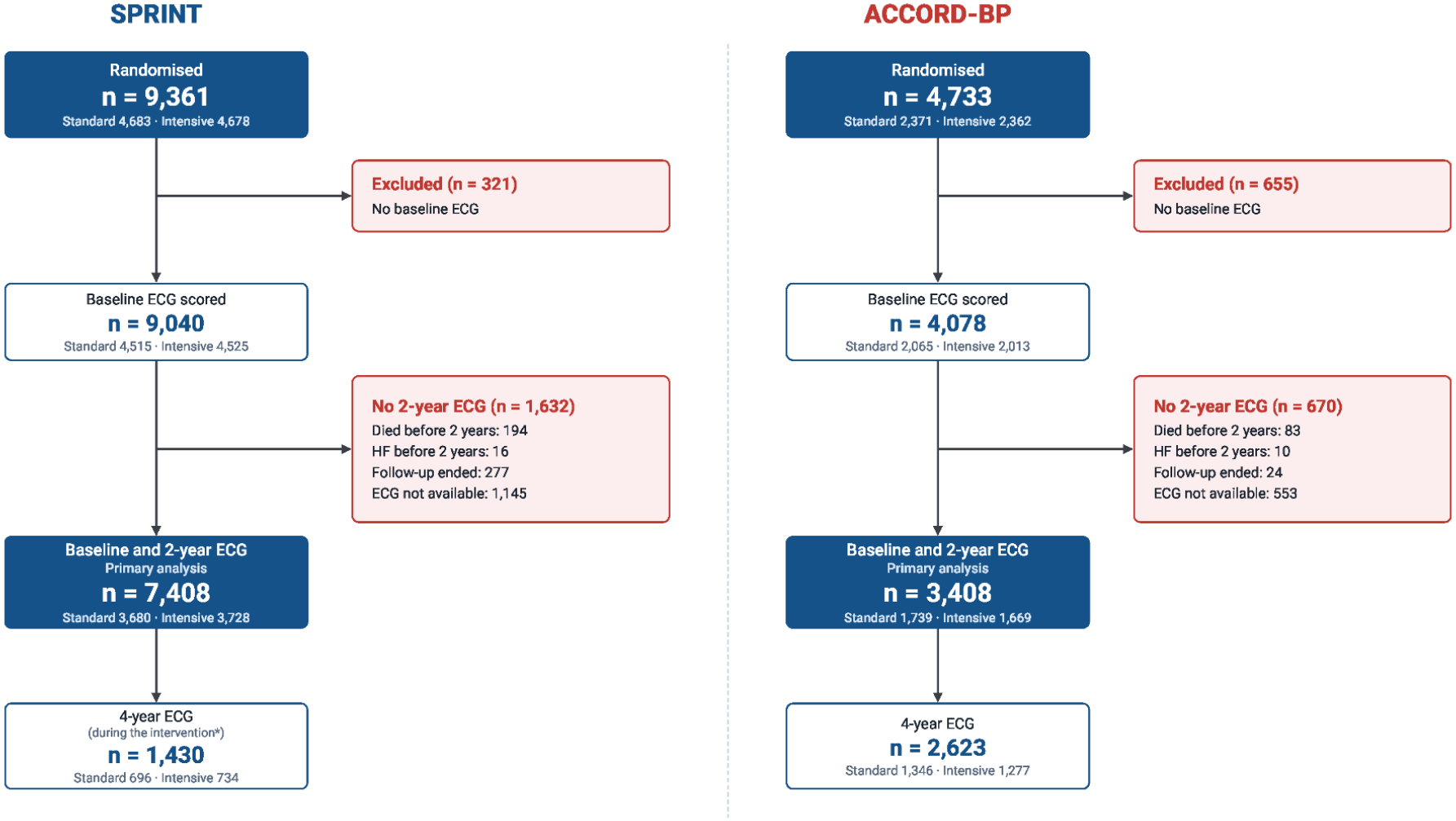
Flow of participants in SPRINT and ACCORD-BP. A baseline ECG was scored when a recording met the quality-control criteria of ECG-Flow-HF. The primary treatment-effect analysis included participants with a scored ECG at baseline and at 2 years; the reasons for a missing 2-year ECG are mutually exclusive. Participants with HF at baseline (309 in SPRINT, 164 in ACCORD-BP) were excluded only from the analyses of incident HF. *The SPRINT intervention was stopped on August 20, 2015, so few participants reached the 4-year visit during the intervention. ACCORD-BP, blood pressure trial of the Action to Control Cardiovascular Risk in Diabetes study; ECG, electrocardiogram; HF, heart failure; SPRINT, Systolic Blood Pressure Intervention Trial.

Baseline characteristics were well balanced between treatment arms in both trials (**Table 1**). Compared with SPRINT participants, ACCORD-BP participants were younger (mean age, 62.7 vs 67.9 years), more often women (47.6% vs 35.5%) and more often had prior CVD (33.6% vs 20.1%). All ACCORD-BP participants had type 2 diabetes. The median calibrated 5-year ECG-Flow-HF risk at baseline was 1.9% in SPRINT and 2.5% in ACCORD-BP.

**Table 1.**
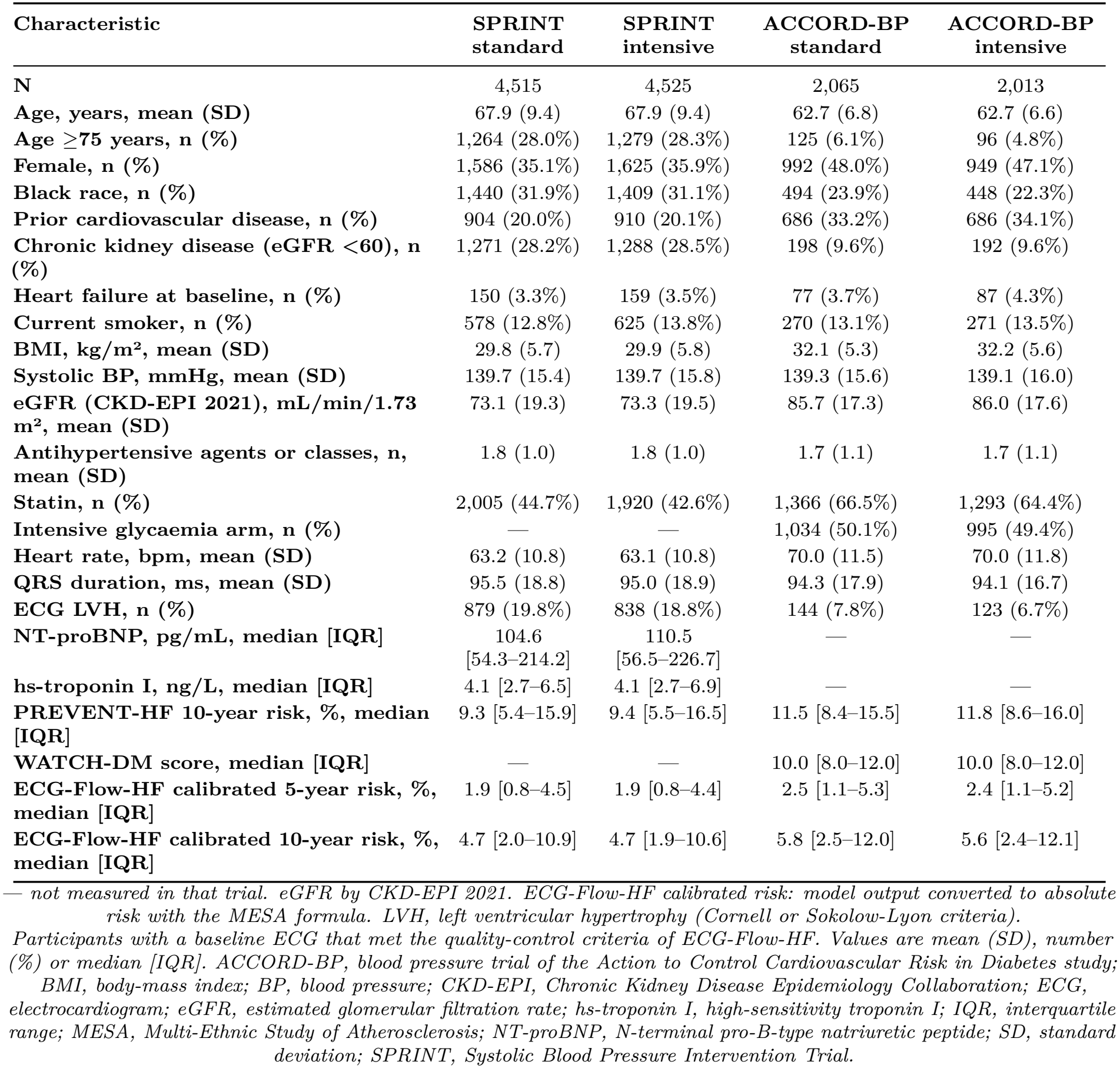
Baseline characteristics of participants with a scored baseline ECG, by randomized arm.

| **Characteristic** | **SPRINT standard** | **SPRINT intensive** | **ACCORD-BP standard** | **ACCORD-BP intensive** |
|---|---|---|---|---|
| **N** | 4,515 | 4,525 | 2,065 | 2,013 |
| **Age, years, mean (SD)** | 67.9 (9.4) | 67.9 (9.4) | 62.7 (6.8) | 62.7 (6.6) |
| **Age ≥75 years, n (%)** | 1,264 (28.0%) | 1,279 (28.3%) | 125 (6.1%) | 96 (4.8%) |
| **Female, n (%)** | 1,586 (35.1%) | 1,625 (35.9%) | 992 (48.0%) | 949 (47.1%) |
| **Black race, n (%)** | 1,440 (31.9%) | 1,409 (31.1%) | 494 (23.9%) | 448 (22.3%) |
| **Prior cardiovascular disease, n (%)** | 904 (20.0%) | 910 (20.1%) | 686 (33.2%) | 686 (34.1%) |
| **Chronic kidney disease (eGFR <60), n (%)** | 1,271 (28.2%) | 1,288 (28.5%) | 198 (9.6%) | 192 (9.6%) |
| **Heart failure at baseline, n (%)** | 150 (3.3%) | 159 (3.5%) | 77 (3.7%) | 87 (4.3%) |
| **Current smoker, n (%)** | 578 (12.8%) | 625 (13.8%) | 270 (13.1%) | 271 (13.5%) |
| **BMI, kg/m<sup>2</sup>, mean (SD)** | 29.8 (5.7) | 29.9 (5.8) | 32.1 (5.3) | 32.2 (5.6) |
| **Systolic BP, mmHg, mean (SD)** | 139.7 (15.4) | 139.7 (15.8) | 139.3 (15.6) | 139.1 (16.0) |
| **eGFR (CKD-EPI 2021), mL/min/1.73 m<sup>2</sup>, mean (SD)** | 73.1 (19.3) | 73.3 (19.5) | 85.7 (17.3) | 86.0 (17.6) |
| **Antihypertensive agents or classes, n, mean (SD)** | 1.8 (1.0) | 1.8 (1.0) | 1.7 (1.1) | 1.7 (1.1) |
| **Statin, n (%)** | 2,005 (44.7%) | 1,920 (42.6%) | 1,366 (66.5%) | 1,293 (64.4%) |
| **Intensive glycaemia arm, n (%)** | — | — | 1,034 (50.1%) | 995 (49.4%) |
| **Heart rate, bpm, mean (SD)** | 63.2 (10.8) | 63.1 (10.8) | 70.0 (11.5) | 70.0 (11.8) |
| **QRS duration, ms, mean (SD)** | 95.5 (18.8) | 95.0 (18.9) | 94.3 (17.9) | 94.1 (16.7) |
| **ECG LVH, n (%)** | 879 (19.8%) | 838 (18.8%) | 144 (7.8%) | 123 (6.7%) |
| **NT-proBNP, pg/mL, median [IQR]** | 104.6 [54.3–214.2] | 110.5 [56.5–226.7] | — | — |
| **hs-troponin I, ng/L, median [IQR]** | 4.1 [2.7–6.5] | 4.1 [2.7–6.9] | — | — |
| **PREVENT-HF 10-year risk, %, median [IQR]** | 9.3 [5.4–15.9] | 9.4 [5.5–16.5] | 11.5 [8.4–15.5] | 11.8 [8.6–16.0] |
| **WATCH-DM score, median [IQR]** | — | — | 10.0 [8.0–12.0] | 10.0 [8.0–12.0] |
| **ECG-Flow-HF calibrated 5-year risk, %, median [IQR]** | 1.9 [0.8–4.5] | 1.9 [0.8–4.4] | 2.5 [1.1–5.3] | 2.4 [1.1–5.2] |
| **ECG-Flow-HF calibrated 10-year risk, %, median [IQR]** | 4.7 [2.0–10.9] | 4.7 [1.9–10.6] | 5.8 [2.5–12.0] | 5.6 [2.4–12.1] |

*— not measured in that trial. eGFR by CKD-EPI 2021. ECG-Flow-HF calibrated risk: model output converted to absolute risk with the MESA formula. LVH, left ventricular hypertrophy (Cornell or Sokolow-Lyon criteria).*
*Participants with a baseline ECG that met the quality-control criteria of ECG-Flow-HF. Values are mean (SD), number (%) or median [IQR]. ACCORD-BP, blood pressure trial of the Action to Control Cardiovascular Risk in Diabetes study; BMI, body-mass index; BP, blood pressure; CKD-EPI, Chronic Kidney Disease Epidemiology Collaboration; ECG, electrocardiogram; eGFR, estimated glomerular filtration rate; hs-troponin I, high-sensitivity troponin I; IQR, interquartile range; MESA, Multi-Ethnic Study of Atherosclerosis; NT-proBNP, N-terminal pro-B-type natriuretic peptide; SD, standard deviation; SPRINT, Systolic Blood Pressure Intervention Trial.*

### Effect of intensive blood-pressure lowering on the ECG-Flow-HF score

The ECG-Flow-HF score increased over time in both treatment arms of both trials, but the increase was smaller with intensive treatment (**Figure 2**). From baseline to 2 years, the mean score increased by 0.115 SD with standard treatment and by 0.059 SD with intensive treatment in SPRINT (adjusted difference, −0.060 SD; 95% CI, −0.090 to −0.030). In ACCORD-BP, it increased by 0.107 SD with standard treatment and remained almost unchanged with intensive treatment (0.017 SD; adjusted difference, −0.098 SD; 95% CI, −0.144 to −0.052). In the pooled analysis, intensive treatment resulted in a 0.072-SD lower score at 2 years (95% CI, 0.046–0.097; P for heterogeneity = 0.18), corresponding to an 8% lower calibrated HF hazard (ratio, 0.92; 95% CI, 0.89–0.95). The difference between arms was evident at 2 years and persisted at 4 years (SPRINT, − 0.090 SD; ACCORD-BP, −0.082 SD); in SPRINT, it remained after the intervention ended (−0.079 SD). The effect was in the same direction but smaller with the 10-year output of the model (pooled difference, −0.050 SD; 95% CI, − 0.074 to −0.025; **Supplementary Table S4**). It was consistent across the sensitivity analyses, including those that addressed missing 2-year ECGs, and intensive glycemic treatment, used as a negative control in ACCORD-BP, did not change the score (**Supplementary Table S5**). The effect was similar across most subgroups but was not observed in SPRINT participants aged ≥75 years (P for interaction <0.001; **Supplementary Table S6**).

**Figure 2.**
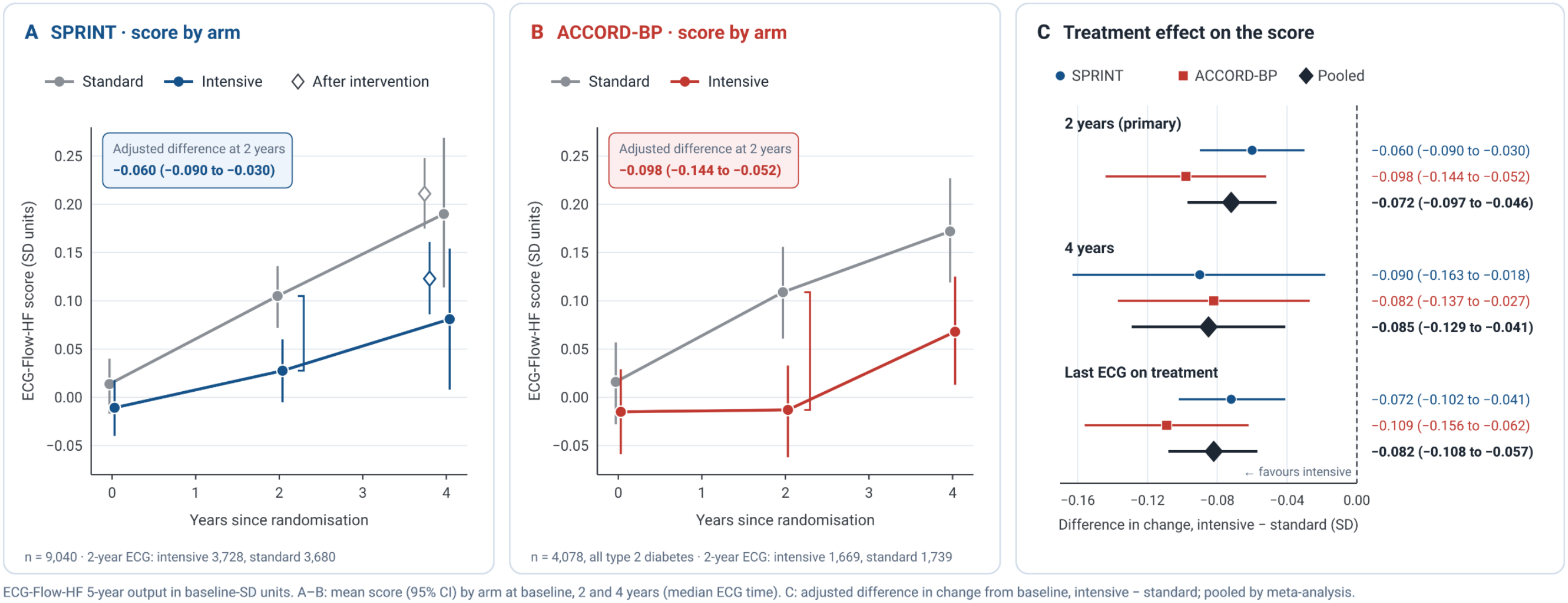
A and B, Mean ECG-Flow-HF score (5-year output, in units of the baseline SD of each trial) by randomized arm at baseline, 2 years and 4 years in SPRINT (A) and ACCORD-BP (B). Points are placed at the median time of the ECGs; vertical bars are 95% CIs. Open diamonds in A show the first ECG recorded after the SPRINT intervention ended, and the boxes give the adjusted difference in the change from baseline to 2 years (primary analysis). C, Adjusted difference (intensive minus standard) in the change in the score to 2 years, 4 years and the last ECG during the intervention, by trial and pooled by fixed-effect meta-analysis (analysis of covariance adjusted for the baseline score and, in ACCORD-BP, the glycemia arm). Values below zero indicate a smaller rise in the score with intensive treatment. ACCORD-BP, blood pressure trial of the Action to Control Cardiovascular Risk in Diabetes study; CI, confidence interval; ECG, electrocardiogram; SD, standard deviation; SPRINT, Systolic Blood Pressure Intervention Trial.

### Baseline ECG-Flow-HF score and incident Heart Failure

A higher baseline ECG-Flow-HF score was associated with a higher risk of incident HF in both trials. After adjustment for age, sex, race, SBP, eGFR, prior CVD and treatment arm, the HR per 1-SD higher score was 2.58 (95% CI, 2.08–3.21) in SPRINT and 3.28 (95% CI, 2.59–4.15) in ACCORD-BP (pooled HR, 2.88; 95% CI, 2.46–3.38). Further adjustment for the PREVENT-HF components did not materially change this association (pooled HR, 2.77; 95% CI, 2.36–3.26; **Table 2**). ECG-Flow-HF alone had a C statistic of 0.788 (95% CI, 0.744–0.826) in SPRINT and 0.799 (95% CI, 0.762–0.837) in ACCORD-BP. These values exceeded those of PREVENT-HF (0.765 and 0.635, respectively), Cornell voltage, eGFR, UACR and SBP, and were similar to that of NT-proBNP in SPRINT (0.792). Adding ECG-Flow-HF to PREVENT-HF increased the C statistic to 0.823 in SPRINT and 0.803 in ACCORD-BP (**Table 2**). Results were similar with the 10-year output and with the alternative SPRINT definitions of the HF outcome (**Supplementary Table S7**). Predicted risk was somewhat higher than observed risk (O/E ratio, 0.77 in SPRINT and 0.81 in ACCORD-BP), with calibration slopes close to 1 (**Supplementary Table S8** and **Supplementary Figure S1**). The baseline score correlated with NT-proBNP and high-sensitivity troponin I and, in the SPRINT cardiac magnetic resonance substudy, with left ventricular mass (**Supplementary Table S9**).

**Table 2.** Baseline ECG-Flow-HF predicted risk and incident heart failure in SPRINT and ACCORD-BP: association, discrimination and comparison with established markers.

|  | **SPRINT** |  | **ACCORD-BP** |  | **Pooled** |  |
|---|---|---|---|---|---|---|
| **A. Association of the baseline score with incident heart failure (Cox regression; HR per 1-SD higher score)** |  |  |  |  |  |  |
| **Model** | **n (HF events)** | **HR (95% CI)** | **n (HF events)** | **HR (95% CI)** | **HR (95% CI)** | **P het** |
| Unadjusted | 8,640 (131) | 3.33 (2.70–4.11) | 3,914 (122) | 3.59 (2.87–4.50) | 3.45 (2.96–4.02) | 0.63 |
| Adjusted for age and sex | 8,640 (131) | 2.74 (2.21–3.38) | 3,914 (122) | 3.48 (2.77–4.37) | 3.06 (2.62–3.58) | 0.13 |
| Main model: common covariates<sup>a</sup> | 8,607 (130) | 2.58 (2.08–3.21) | 3,899 (122) | 3.28 (2.59–4.15) | 2.88 (2.46–3.38) | 0.14 |
| PREVENT-HF variables, prior CVD and arm<sup>b</sup> | 8,548 (130) | 2.46 (1.98–3.07) | 3,897 (122) | 3.19 (2.51–4.05) | 2.77 (2.36–3.26) | 0.12 |
| Main model + Cornell voltage and ECG LVH | 8,466 (127) | 2.45 (1.95–3.08) | 3,525 (96) | 2.98 (2.27–3.90) | 2.66 (2.23–3.17) | 0.28 |
| Main model + UACR | 8,206 (127) | 2.37 (1.91–2.95) | 3,740 (117) | 3.00 (2.35–3.83) | 2.63 (2.24–3.09) | 0.16 |
| Main model + NT-proBNP and hs-troponin I<sup>c</sup> | 8,124 (123) | 1.65 (1.29–2.09) | — | — | — |  |
| *Sensitivity analyses (main model)* |  |  |  |  |  |  |
| Competing risk of death (Fine–Gray)<sup>d</sup> | 8,607 (130) | 2.52 (1.98–3.21) | 3,899 (122) | 3.24 (2.50–4.20) | 2.83 (2.37–3.38) | 0.17 |
| No prior CVD | 6,974 (85) | 2.86 (2.19–3.73) | 2,652 (56) | 4.25 (3.03–5.97) | 3.33 (2.70–4.10) | 0.07 |
| No prior CVD and no ECG infarct pattern | 6,450 (71) | 2.90 (2.17–3.87) | 2,201 (31) | 5.04 (3.02–8.43) | 3.31 (2.58–4.26) | 0.07 |
| P for non-linearity (restricted cubic spline) |  | 0.906 |  | 0.642 |  |  |
| **B. Discrimination: C statistic of ECG-Flow-HF and of each marker alone, in the same participants** |  |  |  |  |  |  |
| **Marker** | **C (95% CI)** | **ΔC, ECG-Flow-HF − marker** | **C (95% CI)** | **ΔC, ECG-Flow-HF − marker** | **ΔC, ECG-Flow-HF − marker** | **P het** |
| ECG-Flow-HF, 5-year output<sup>e</sup> | 0.787 (0.748 to 0.826) | *Reference* | 0.799 (0.758 to 0.838) | *Reference* | C 0.793 (0.765 to 0.821) | 0.67 |
| PREVENT-HF<sup>f</sup> | 0.765 (0.717 to 0.811) | 0.022 (−0.032 to 0.078) | 0.635 (0.581 to 0.684) | 0.164 (0.101 to 0.225) | Not pooled<sup>g</sup> | <0.001 |
| WATCH-DM | — | — | 0.710 (0.657 to 0.760) | 0.089 (0.035 to 0.145) | — |  |
| NT-proBNP (log)<sup>c</sup> | 0.792 (0.740 to 0.842) | 0.000 (−0.049 to 0.047) | — | — | — |  |
| hs-troponin I (log)<sup>c</sup> | 0.787 (0.744 to 0.828) | 0.006 (−0.038 to 0.049) | — | — | — |  |
| UACR (log) | 0.692 (0.640 to 0.746) | 0.094 (0.030 to 0.161) | 0.701 (0.648 to 0.751) | 0.100 (0.033 to 0.166) | 0.097 (0.050 to 0.143) | 0.90 |
| eGFR | 0.657 (0.600 to 0.712) | 0.130 (0.062 to 0.200) | 0.586 (0.531 to 0.636) | 0.213 (0.152 to 0.283) | 0.174 (0.126 to 0.221) | 0.09 |
| Cornell voltage | 0.595 (0.532 to 0.648) | 0.193 (0.129 to 0.262) | 0.568 (0.507 to 0.622) | 0.231 (0.165 to 0.302) | 0.212 (0.164 to 0.259) | 0.44 |
| Systolic BP | 0.513 (0.460 to 0.571) | 0.276 (0.207 to 0.341) | 0.523 (0.464 to 0.573) | 0.276 (0.221 to 0.344) | 0.276 (0.231 to 0.321) | 0.99 |
| **C. Incremental value: C statistic of each marker with ECG-Flow-HF added** |  |  |  |  |  |  |
|  | **SPRINT** |  | **ACCORD-BP** |  | **Pooled** |  |
| **Marker + ECG-Flow-HF** | **C (95% CI)** | **Gain in C (95% CI)** | **C (95% CI)** | **Gain in C (95% CI)** | **Gain in C (95% CI)** | **P het** |
| PREVENT-HF<sup>f</sup> | 0.823 (0.786 to 0.859) | 0.058 (0.029 to 0.085) | 0.803 (0.765 to 0.840) | 0.169 (0.116 to 0.221) | Not pooled<sup>g</sup> | <0.001 |
| WATCH-DM | — | — | 0.810 (0.773 to 0.848) | 0.101 (0.058 to 0.147) | — |  |
| NT-proBNP (log)<sup>c</sup> | 0.826 (0.780 to 0.867) | 0.034 (0.013 to 0.054) | — | — | — |  |
| hs-troponin I (log)<sup>c</sup> | 0.825 (0.786 to 0.860) | 0.038 (0.007 to 0.071) | — | — | — |  |
| UACR (log) | 0.814 (0.777 to 0.850) | 0.122 (0.078 to 0.170) | 0.828 (0.791 to 0.862) | 0.126 (0.076 to 0.177) | 0.124 (0.090 to 0.158) | 0.91 |
| eGFR | 0.803 (0.765 to 0.839) | 0.146 (0.093 to 0.193) | 0.802 (0.766 to 0.839) | 0.215 (0.160 to 0.276) | 0.176 (0.138 to 0.213) | 0.08 |
| Cornell voltage | 0.789 (0.747 to 0.827) | 0.194 (0.133 to 0.259) | 0.799 (0.761 to 0.834) | 0.231 (0.168 to 0.301) | 0.212 (0.166 to 0.257) | 0.43 |
| Systolic BP | 0.785 (0.740 to 0.824) | 0.272 (0.202 to 0.340) | 0.799 (0.761 to 0.837) | 0.276 (0.219 to 0.347) | 0.274 (0.227 to 0.321) | 0.94 |

*Participants with a baseline ECG and no heart failure at baseline. ECG-Flow-HF score: MESA-calibrated linear predictor of the 5-year output, standardized to each trial's baseline SD; HRs are per 1-SD higher score. Heart failure: SPRINT, adjudicated acute decompensated heart failure during the intervention period (final data); ACCORD-BP, adjudicated fatal or nonfatal heart failure during the trial period. All trial-level and pooled HRs had P<0.001. Pooled estimates: fixed-effect inverse-variance meta-analysis (log HR for panel A; C statistic and its differences for panels B and C); P het, Cochran Q test of heterogeneity between the two trials.*
*Panels B and C: Harrell's C statistic. ECG-Flow-HF was evaluated as the score itself, without model fitting. Each marker alone, and each marker with ECG-Flow-HF added, was entered in a Cox model whose linear predictor was obtained by 5-fold cross-fitting. 95% CIs from 500 bootstrap resamples. Each comparison used the participants with both measures (SPRINT 8,150–8,640 participants, 124–131 events; ACCORD-BP 3,751–3,914 participants, 117–122 events). All markers were measured at baseline.*
*<sup>a</sup> Age, sex, Black race, systolic BP, eGFR, prior cardiovascular disease and randomized BP arm; in ACCORD-BP also the randomized glycemia arm.*
*<sup>b</sup> Variables of the PREVENT-HF base model, with prior cardiovascular disease and randomized arm.*
*<sup>c</sup> SPRINT only; not measured in ACCORD-BP.*
*<sup>d</sup> Subdistribution HR, with death without heart failure as a competing event.*
*<sup>e</sup> C statistic in participants with PREVENT-HF available; in the other comparison sets it ranged from 0.785 to 0.793 in SPRINT and from 0.799 to 0.801 in ACCORD-BP. The pooled column shows the pooled C statistic of ECG-Flow-HF.*
*<sup>f</sup> 10-year PREVENT-HF risk recalculated at the baseline visit.*
*<sup>g</sup> Not pooled because of strong heterogeneity between trials (P<0.001; I<sup>2</sup> 91% for the difference and 92% for the gain); trial-specific estimates are shown.*
*ACCORD-BP, blood pressure trial of the Action to Control Cardiovascular Risk in Diabetes study; BP, blood pressure; CI, confidence interval; CVD, cardiovascular disease; ECG, electrocardiogram; eGFR, estimated glomerular filtration rate; HF, heart failure; HR, hazard ratio; hs-troponin I, high-sensitivity troponin I; LVH, left ventricular hypertrophy; MESA, Multi-Ethnic Study of Atherosclerosis; NT-proBNP, N-terminal pro-B-type natriuretic peptide; SD, standard deviation; SPRINT, Systolic Blood Pressure Intervention Trial; UACR, urine albumin-to-creatinine ratio; ΔC, difference in C statistic.*

### Change in the ECG-Flow-HF score and subsequent Heart Failure

Among 10,296 participants who were alive and free of HF at the 2-year ECG, 128 subsequently developed HF. Each 1-SD increase in the score between baseline and 2 years was associated with a near doubling of subsequent HF risk, independent of the baseline score (pooled HR, 1.91; 95% CI, 1.53–2.39). Adding the 2-year change in the score to a model containing the baseline score and clinical covariates (age, sex, Black race, SBP, eGFR, prior CVD and randomized arm) improved the C statistic by 0.030 (95% CI, 0.014–0.046). In models that contained both scores, the 2-year score remained strongly associated with HF in both trials (**Supplementary Table S10**). This association was largely unchanged after adjustment for the baseline values and 2-year changes in SBP (HR, 1.90), PREVENT-HF (HR, 1.94) and ECG LVH (HR, 2.05). In SPRINT, it also persisted after adjustment for NT-proBNP (HR, 1.74; 95% CI, 1.23–2.47) and high-sensitivity troponin I (HR, 1.96; 95% CI, 1.38–2.78). The association remained after adjustment for all these markers together (pooled HR, 1.88; 95% CI, 1.46–2.43; Table 3). On the absolute-risk scale, each 1-percentage-point lower predicted 5-year risk at 2 years, relative to baseline, was associated with a 7% lower risk of subsequent HF (95% CI, 4%–9%; **Supplementary Table S11**). The association was approximately linear (**Supplementary Figure S2**), and the calibration-of-change slope did not differ significantly from 1 (pooled slope, 0.90; 95% CI, 0.63–1.16; **Supplementary Table S11**). Updating predicted risk at 2 years improved categorical risk classification in SPRINT but not significantly in ACCORD-BP (NRI, 0.47 [95% CI, 0.24–0.64] and 0.12 [95% CI, −0.07 to 0.27], respectively; **Supplementary Table S12**).

**Table 3.** Change in ECG-Flow-HF predicted risk from baseline to Two years and subsequent heart failure in SPRINT and ACCORD-BP.

|  | **SPRINT** |  | **ACCORD-BP** |  | **Pooled** |  |
|---|---|---|---|---|---|---|
| **A. Continuous change in the score from baseline to 2 years (HR per 1-SD increase in the change)** |  |  |  |  |  |  |
| **Model** | **n (HF events)** | **HR (95% CI)** | **n (HF events)** | **HR (95% CI)** | **HR (95% CI)** | **P het** |
| Model 1: baseline score | 7,085 (50) | 2.53 (1.81–3.53) | 3,249 (78) | 1.83 (1.37–2.45) | 2.10 (1.69–2.62) | 0.15 |
| Model 2: + age and sex | 7,085 (50) | 2.23 (1.59–3.14) | 3,249 (78) | 1.79 (1.34–2.39) | 1.96 (1.57–2.45) | 0.33 |
| Model 3: + common covariates (main model)<sup>a</sup> | 7,057 (50) | 2.17 (1.55–3.05) | 3,239 (78) | 1.74 (1.30–2.33) | 1.91 (1.53–2.39) | 0.33 |
| Model 4: PREVENT-HF variables, prior CVD and arm<sup>b</sup> | 7,012 (50) | 2.07 (1.47–2.93) | 3,239 (78) | 1.72 (1.28–2.31) | 1.86 (1.49–2.33) | 0.42 |
| Model 3, competing risk of death (Fine–Gray)<sup>c</sup> | 7,057 (50) | 2.17 (1.49–3.16) | 3,239 (78) | 1.73 (1.28–2.34) | 1.89 (1.49–2.39) | 0.36 |
| **B. Model 3 with additional adjustment for the baseline value and change in other markers (HR per 1-SD increase in the change)** |  |  |  |  |  |  |
| + Systolic BP | 7,054 (50) | 2.17 (1.55–3.05) | 3,235 (78) | 1.73 (1.29–2.31) | 1.90 (1.53–2.38) | 0.31 |
| + PREVENT-HF | 6,950 (49) | 2.31 (1.63–3.27) | 3,198 (76) | 1.70 (1.26–2.29) | 1.94 (1.55–2.43) | 0.19 |
| + Heart rate | 7,057 (50) | 2.13 (1.50–3.01) | 3,239 (78) | 1.70 (1.26–2.29) | 1.87 (1.49–2.34) | 0.33 |
| + ECG voltage | 6,829 (49) | 2.50 (1.74–3.58) | 3,237 (78) | 1.76 (1.31–2.37) | 2.03 (1.61–2.54) | 0.14 |
| + ECG LVH at baseline and at 2 years | 6,862 (49) | 2.24 (1.58–3.18) | 2,831 (59) | 1.88 (1.35–2.64) | 2.05 (1.61–2.61) | 0.48 |
| + UACR and eGFR | 6,267 (45) | 2.20 (1.53–3.17) | 2,878 (71) | 1.54 (1.13–2.09) | 1.79 (1.41–2.26) | 0.14 |
| + NT-proBNP<sup>d</sup> | 6,522 (48) | 1.74 (1.23–2.47) | — | — | — |  |
| + hs-troponin I<sup>d</sup> | 6,541 (48) | 1.96 (1.38–2.78) | — | — | — |  |
| + NT-proBNP and hs-troponin I<sup>d</sup> | 6,513 (48) | 1.66 (1.16–2.37) | — | — | — |  |
| Fully adjusted<sup>e</sup> | 6,240 (46) | 1.94 (1.32–2.84) | 2,797 (57) | 1.84 (1.30–2.59) | 1.88 (1.46–2.43) | 0.84 |
| **C. Sensitivity analyses of Model 3 (HR per 1-SD increase in the change)** |  |  |  |  |  |  |
| Inverse-probability weighted for a missing 2-year ECG | 7,057 (50) | 2.16 (1.48–3.15) | 3,239 (78) | 1.75 (1.29–2.36) | 1.90 (1.50–2.40) | 0.39 |
| Excluding prior CVD | 5,739 (32) | 2.58 (1.67–3.97) | 2,228 (37) | 1.93 (1.28–2.93) | 2.22 (1.65–2.99) | 0.35 |
| Excluding prior CVD and ECG infarct pattern at baseline | 5,317 (26) | 2.23 (1.40–3.56) | 1,855 (22) | 1.66 (0.97–2.83) | 1.96 (1.38–2.79) | 0.41 |
| HF outcome: 2015 primary publication data<sup>d</sup> | 7,068 (47) | 2.26 (1.61–3.19) | — | — | — |  |
| HF outcome: full follow-up through post-trial close-out<sup>d</sup> | 7,077 (85) | 1.85 (1.42–2.42) | — | — | — |  |
| **D. Model 3 by randomized arm and by baseline score (HR per 1-SD increase in the change)** |  |  |  |  |  |  |
| Standard BP target | 3,505 (33) | 2.33 (1.55–3.50) | 1,653 (42) | 2.33 (1.51–3.58) | 2.33 (1.73–3.13) | 1.00 |
| Intensive BP target | 3,552 (17) | 1.90 (1.02–3.54) | 1,586 (36) | 1.33 (0.89–1.99) | 1.47 (1.05–2.07) | 0.35 |
| P for interaction (change × arm) |  | 0.38 |  | 0.21 |  |  |
| Lowest third of baseline score<sup>f</sup> | — | Not estimable | — | Not estimable | — |  |
| Middle third of baseline score | 2,397 (13) | 4.38 (2.11–9.12) | 1,114 (14) | 1.85 (1.02–3.34) | 2.60 (1.64–4.12) | 0.07 |
| Highest third of baseline score | 2,188 (32) | 2.13 (1.28–3.56) | 998 (57) | 1.75 (1.20–2.55) | 1.88 (1.38–2.54) | 0.54 |
| **E. Time-updated Cox models using every ECG (HR per 1 baseline SD)** |  |  |  |  |  |  |
| **Time-varying term** | **n (HF events)** | **HR (95% CI)** | **n (HF events)** | **HR (95% CI)** | **HR (95% CI)** | **P het** |
| Current score | 8,607 (130) | 3.07 (2.36–3.99) | 3,899 (122) | 3.60 (2.80–4.62) | 3.34 (2.78–4.00) | 0.39 |
| Change from baseline, adjusted for the baseline score | 8,607 (130) | 3.20 (2.01–5.09) | 3,899 (122) | 2.53 (1.70–3.75) | 2.79 (2.06–3.77) | 0.45 |
|  | **SPRINT** |  | **ACCORD-BP** |  | **Pooled** |  |
| Current score, 6-month lag<sup>g</sup> | 8,607 (130) | 2.85 (2.24–3.64) | 3,899 (122) | 3.42 (2.67–4.39) | 3.12 (2.62–3.71) | 0.30 |
| Change from baseline, 6-month lag<sup>g</sup> | 8,607 (130) | 2.79 (1.78–4.39) | 3,899 (122) | 2.25 (1.43–3.54) | 2.51 (1.82–3.45) | 0.51 |

*Landmark analyses (panels A–D) start at the 2-year ECG and include participants with baseline and 2-year ECGs who were alive and free of heart failure at the 2-year ECG; median follow-up after the landmark was 1.2 years in SPRINT and 3.0 years in ACCORD-BP. One SD of the 2-year change equaled 0.70 baseline SD in SPRINT and 0.73 in ACCORD-BP; HRs estimated per baseline SD were rescaled by these factors so that all HRs in panels A–D are per 1-SD increase in the change. Heart failure: SPRINT, adjudicated acute decompensated heart failure during the intervention period (final data); ACCORD-BP, adjudicated fatal or nonfatal heart failure during the trial period. Pooled estimates: fixed-effect inverse-variance meta-analysis; P het, Cochran Q test of heterogeneity between the trials.*
*<sup>a</sup> Adjusted for the baseline score, age, sex, Black race, systolic BP, eGFR, prior cardiovascular disease and randomized BP arm; in ACCORD-BP also the randomized glycemia arm. All later models build on Model 3 unless stated.*
*<sup>b</sup> Baseline score with the variables of the PREVENT-HF base model, prior cardiovascular disease and randomized arm.*
*<sup>c</sup> Subdistribution HR, with death without heart failure as a competing event.*
*<sup>d</sup> SPRINT only: NT-proBNP and hs-troponin I were not measured in ACCORD-BP, and the alternative outcome data sets exist only for SPRINT. Biomarker change from baseline to 12 months.*
*<sup>e</sup> Model 3 plus the baseline value and change of systolic BP and PREVENT-HF, ECG LVH at baseline and at 2 years and, in SPRINT, the baseline value and change of NT-proBNP and hs-troponin I.*
*<sup>f</sup> Not estimated because of too few heart-failure events after the landmark.*
*<sup>g</sup> The score is counted only from 6 months after each ECG, to limit reverse causation.*
*ACCORD-BP, blood pressure trial of the Action to Control Cardiovascular Risk in Diabetes study; BP, blood pressure; CI, confidence interval; CVD, cardiovascular disease; ECG, electrocardiogram; eGFR, estimated glomerular filtration rate; HF, heart failure; HR, hazard ratio; hs-troponin I, high-sensitivity troponin I; LVH, left ventricular hypertrophy; NT-proBNP, N-terminal pro-B-type natriuretic peptide; SD, standard deviation; SPRINT, Systolic Blood Pressure Intervention Trial; UACR, urine albumin-to-creatinine ratio.*

Changes in risk category showed a consistent pattern across both trials (**Figure 3**). Among participants whose 10-year risk was not low (≥ 5%) at baseline, those whose risk moved to a lower category had a lower HF incidence than those whose risk remained in the same or a higher category. In SPRINT, the rates were 2.2 vs 13.7 per 1,000 person-years. In ACCORD-BP, they were 3.5 vs 18.0 per 1,000 person-years. Participants whose risk remained low had the lowest incidence (0.8 and 1.5 per 1,000 person-years in SPRINT and ACCORD-BP, respectively). Those whose risk increased from low to a higher category had a higher incidence: 6.1 per 1,000 person-years in SPRINT and 6.9 per 1,000 person-years in ACCORD-BP (**Figure 3**). These categories were based on the 10-year output of the model; results for both outputs are shown in **Supplementary Table S13**.

**Figure 3.**
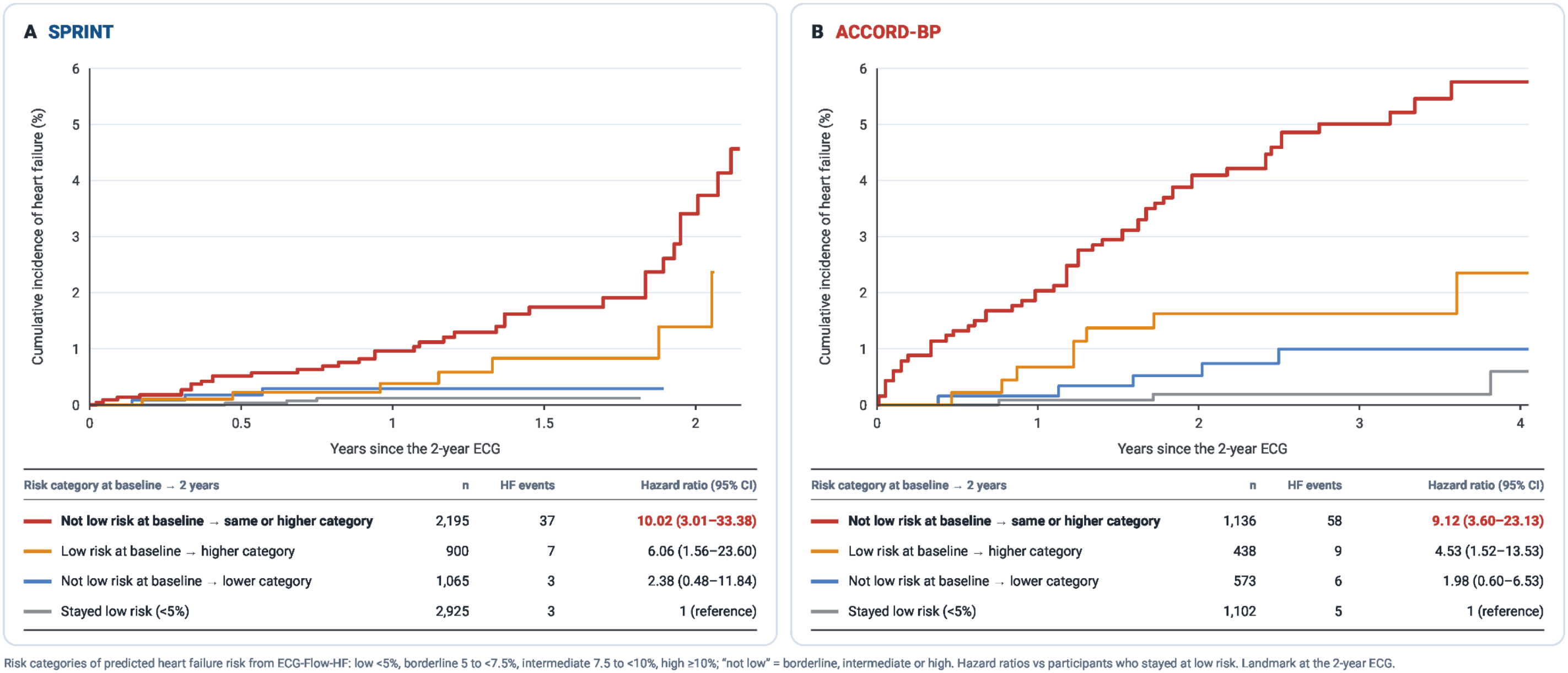
Cumulative incidence of HF after the 2-year ECG in SPRINT (A) and ACCORD-BP (B), by ECG-Flow-HF risk category at baseline and at 2 years, in participants alive and free of HF at the 2-year ECG. Risk categories were defined from the calibrated 10-year predicted risk: low (<5%), borderline (5 to <7.5%), intermediate (7.5 to <10%) and high (≥10%); “not low” denotes borderline, intermediate or high risk. Hazard ratios compare each group with participants who stayed at low risk and are adjusted for age, sex, Black race, SBP, eGFR, prior CVD and randomized arm (in ACCORD-BP also the glycemia arm); their CIs are wide because few events occurred in the low-risk groups. Results for the 5-year output are given in Supplementary Table S13. ACCORD-BP, blood pressure trial of the Action to Control Cardiovascular Risk in Diabetes study; CI, confidence interval; CVD, cardiovascular disease; ECG, electrocardiogram; eGFR, estimated glomerular filtration rate; HF, heart failure; SBP, systolic blood pressure; SPRINT, Systolic Blood Pressure Intervention Trial.

### Comparison with other markers for treatment monitoring

Most markers changed in response to intensive treatment, but for most of them the change was not associated with subsequent HF. Examples include Cornell voltage (pooled HR per SD of change, 1.11; 95% CI, 0.94–1.32), PREVENT-HF (HR, 1.14; 95% CI, 0.96–1.36) and SBP (HR, 1.30; 95% CI, 0.96–1.75). Changes in UACR (HR, 1.34; 95% CI, 1.13–1.59), heart rate (HR, 1.28; 95% CI, 1.07–1.54), corrected QT (QTc) interval (HR, 1.21; 95% CI, 1.04–1.42) and QRS duration (HR, 1.13; 95% CI, 1.01–1.27) were associated with subsequent HF, but more weakly than the change in ECG-Flow-HF, and none of them significantly improved the C statistic. Among markers available in both trials, ECG-Flow-HF most clearly met both requirements: it responded to treatment, and its change predicted HF. In SPRINT, changes in NT-proBNP (HR, 1.70; 95% CI, 1.29–2.24) and high-sensitivity troponin I (HR, 1.50; 95% CI, 1.24–1.82) were also associated with subsequent HF (**Figure 4**). Trial-specific estimates are given in **Supplementary Tables S14 and S15**. In comparisons within the same participants, each change was added to a model containing the baseline values of both markers and the clinical covariates. The change in ECG-Flow-HF improved the C statistic more than the change in SBP, PREVENT-HF, eGFR or Cornell voltage, whereas its differences from UACR, NT-proBNP and high-sensitivity troponin I were not statistically significant (**Supplementary Table S16**).

**Figure 4.**
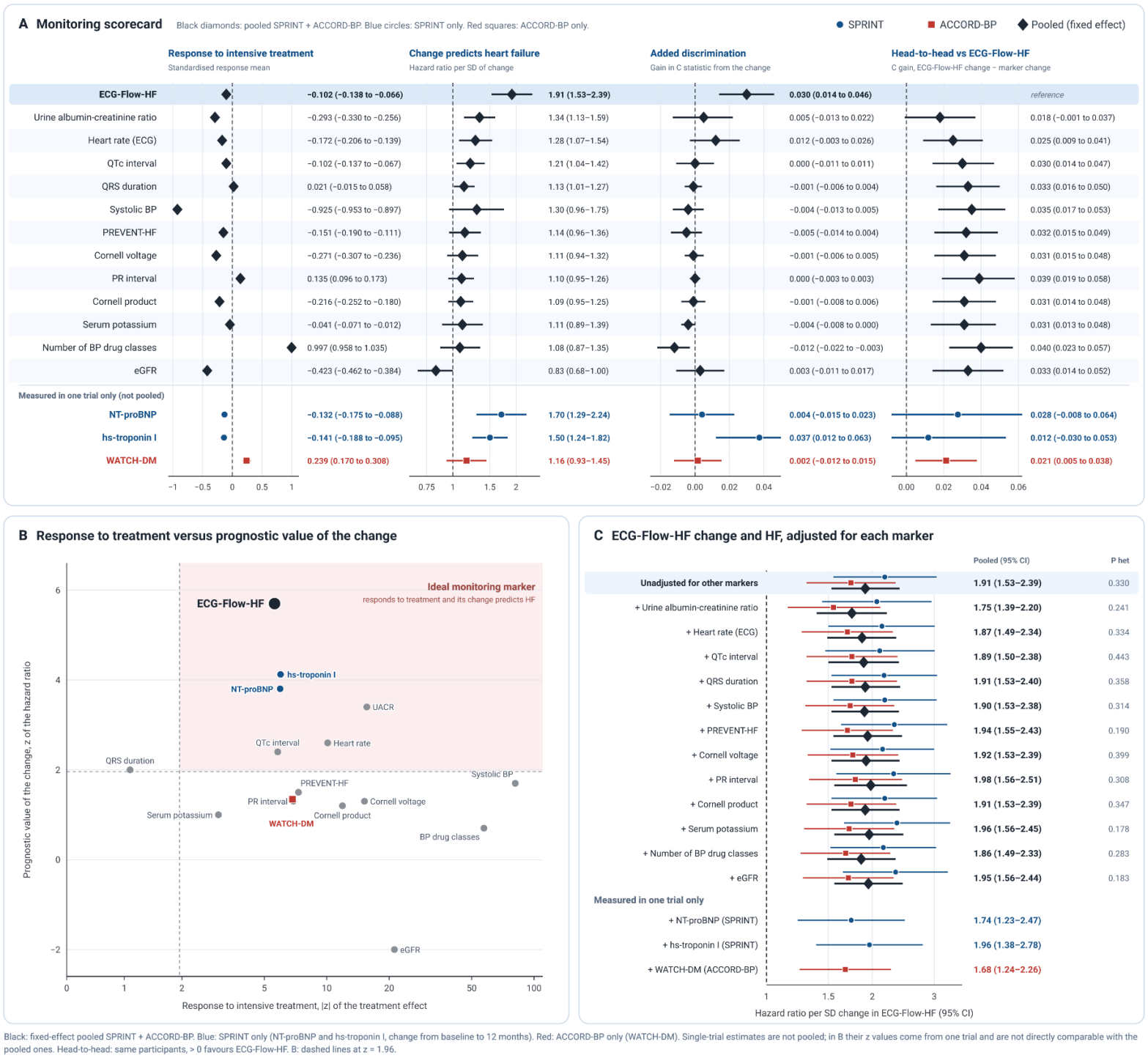
A, For ECG-Flow-HF and each comparator: response to intensive treatment (standardized response mean, the treatment effect divided by the SD of the change in the standard-treatment arm); hazard ratio for subsequent HF per 1-SD change in the marker (landmark analysis at 2 years); gain in C statistic when the change is added to the baseline value and clinical covariates; and the head-to-head difference in gain between ECG-Flow-HF and the marker, estimated in the same participants with each change added to a model that contained the baseline values of both markers and the covariates (values above zero favor ECG-Flow-HF). Black diamonds are fixed-effect pooled estimates; blue circles are markers measured only in SPRINT (NT-proBNP and high-sensitivity troponin I, change from baseline to 12 months), and red squares the marker measured only in ACCORD-BP (WATCH-DM). B, Strength of the response to treatment (absolute z value of the treatment effect) plotted against the prognostic value of the change (z value of the hazard ratio); dashed lines mark z = 1.96, and z values from a single trial are not directly comparable with pooled values. C, Hazard ratio for HF per 1-SD change in ECG-Flow-HF after additional adjustment for the baseline value and the change of each marker. Horizontal bars are 95% CIs. Trial-specific estimates are given in Supplementary Tables S14 to S16. ACCORD-BP, blood pressure trial of the Action to Control Cardiovascular Risk in Diabetes study; BP, blood pressure; CI, confidence interval; ECG, electrocardiogram; eGFR, estimated glomerular filtration rate; HF, heart failure; hs-troponin I, high-sensitivity troponin I; NT-proBNP, N-terminal pro-B-type natriuretic peptide; P het, P value for heterogeneity between the trials; QTc, corrected QT interval; SD, standard deviation; SPRINT, Systolic Blood Pressure Intervention Trial; UACR, urine albumin-to-creatinine ratio.

## Discussion

In two randomized trials of intensive versus standard BP lowering, three main findings emerged. First, baseline HF risk estimated by ECG-Flow-HF was strongly associated with incident HF. This association was independent of PREVENT-HF, randomized BP treatment, UACR, NT-proBNP and troponin levels, LVH and conventional ECG measures. Second, predicted HF risk estimated by ECG-Flow-HF responded to treatment. It rose more slowly over time with intensive than with standard BP lowering, and this effect was consistent in both trials, including in participants with type 2 diabetes. Third, changes in predicted risk carried prognostic information. A rise in risk was associated with subsequent HF, independent of baseline risk, and the other covariates. Risk trajectories also separated participants clearly by HF incidence. Incidence was lowest in those who remained at low risk, followed by those whose elevated risk declined and then those whose low risk increased. It was highest in those whose elevated risk stayed the same or increased. By contrast, BP, PREVENT-HF, and eGFR also changed with treatment, but their changes were not associated with subsequent HF. Together, these findings suggest that ECG-Flow-HF risk estimates respond to BP treatment, and that following these estimates over time may help monitor whether HF prevention is working.

Current guidelines recommend a risk-based approach to HF prevention. In this approach, HF risk is first estimated with a multivariable risk equation such as PREVENT-HF. The estimate is then refined with personalized risk factors, such as chronic inflammatory disease, cardiotoxic cancer therapy or specific genetic conditions. Natriuretic peptides and echocardiography are then used, guided by these two steps, to screen for subclinical HF. Finally, prevention is started through lifestyle management, BP and diabetes control, kidney protection and ASCVD prevention(3). However, the risk assessment pathway stops at the decision to treat. It gives no guidance on the next step: how to judge whether BP control, or diabetes management with sodium–glucose cotransporter 2 (SGLT2) inhibitors, has lowered HF risk enough, too little, or more than needed.

PREVENT-HF cannot fill this gap, because it was designed for a single risk estimate before preventive treatment begins(8). Three features limit its use during follow-up. First, it was derived in people without CVD(8), so it does not apply to many treated patients; in our study, a fifth of SPRINT participants and a third of ACCORD-BP participants had prior CVD. Second, age is its strongest predictor and does not respond to treatment, so predicted risk continues to rise each year, even in well-treated patients(8). Third, antihypertensive treatment enters the equation as a risk factor(8), which partly offsets the benefit of a lower SBP. Because of these features, a change in PREVENT-HF during treatment may not reflect a true change in HF risk. Our results support this concern: PREVENT-HF fell slightly with intensive treatment, but this fall was not associated with subsequent HF.

Instead, current guidelines monitor HF prevention through a separate target for each risk factor. These are BP below 130/80 mmHg, together with UACR and eGFR, for BP treatment and kidney protection; markers of obesity and glycated hemoglobin, for diabetes and lifestyle control; low-density lipoprotein cholesterol and smoking status, for ASCVD prevention; and natriuretic peptides, troponin and echocardiographic measures such as left ventricular ejection fraction (LVEF) and LVH regression, to follow subclinical cardiac change(3,27). However, each of these markers has limitations. BP monitoring usually relies on office measurements and is rarely combined with ambulatory monitoring, although the two can differ substantially; for example, 24-hour ambulatory SBP has been reported to be about 8.6 mmHg lower than research-grade office BP(29). Home monitoring does not fully solve this problem. It may give daytime readings that are at least as reproducible as those from ambulatory monitoring, but only ambulatory monitoring captures night-time BP, the strongest predictor of outcomes(30). Reaching the BP target is the best-validated modifiable surrogate for HF prevention, and in SPRINT, intensive BP lowering reduced acute decompensated HF by 36%(31). However, a lower BP does not necessarily mean that the heart itself has changed. In SPRINT-HEART, the cardiac magnetic resonance substudy, intensive treatment did not change left ventricular mass, function or fibrosis more than standard treatment, and these measures did not explain its benefit(32). BP monitoring therefore shows whether the treatment target has been reached, but not whether the heart is responding to treatment. A marker that reflects the impact on the heart directly may be more informative. Consistent with this, in our study the change in ECG-Flow-HF risk during treatment was more strongly associated with future HF than the changes in BP, eGFR and UACR.

Natriuretic peptides are also limited as monitoring tools. They are not available everywhere and are usually recommended only once a year, so they are rarely measured at several time points(33). In addition, their levels change with age, obesity and kidney disease, which makes them a less reliable benchmark for monitoring(34). Echocardiography is similarly unsuitable for repeated monitoring. It depends on the operator, is not always accessible, and shows high interobserver variability; for example, differences of 9% in LVEF between operators have been reported(35). Monitoring therefore needs a tool that is widely available, inexpensive enough for repeated use, and reliable.

The ECG is a good candidate for this role. It is inexpensive, available in nearly every clinical setting, and already recommended for all patients with hypertension(9). It can also track the cardiac response to treatment: in earlier studies, regression of ECG LVH during BP treatment was associated with a lower risk of HF, independent of BP(14). However, the ECG contains much more information than LVH. Recent studies have shown that AI applied to the ECG can detect systolic and diastolic dysfunction(36), myocardial fibrosis(37), aortic stenosis(38) and different cardiomyopathies(39), and can identify people at risk of coronary disease(40), diabetes(41) and kidney disease(42). Several AI-ECG models have also been developed for HF. However, most were designed to detect a reduced LVEF or prevalent HF, or to predict only systolic or diastolic dysfunction(36,43), and their output is usually a model score or a neural-network embedding rather than an estimate of a patient’s future HF risk(9). This limits their use for monitoring, because a model score has no clinical scale against which a change can be judged. ECG-Flow-HF was developed to address this gap. Instead of detecting existing disease, it estimates a patient’s absolute risk of incident HF and of its future phenotype(16,20). We have previously shown that it predicts incident HF in people without CVD(20), in adults with type 2 diabetes(16) and in patients with ASCVD, and that it outperforms ECG2HF(44), a previous survival-based AI-ECG model.

These findings have implications for clinical practice. Risk estimation is currently used to select patients for screening and preventive treatment. We propose extending its use to monitoring the response to that treatment. To the best of our knowledge, this is the first study to propose risk-based monitoring for HF prevention, and the first to use an AI-ECG model of HF risk to monitor HF-preventive treatment. Because ECG-Flow-HF performed better when combined with other clinical markers, the best pathway is likely to combine AI evaluated ECG with existing measures, within a framework based on overall HF risk rather than on separate risk factor targets. In practice, however, these measures are not always available together. As a single, inexpensive source of risk estimation, AI based ECG evaluation offers an opportunity to monitor patients, particularly on a large scale. In future, it could also be evaluated as an intermediate outcome for comparing preventive treatments. Prospective interventional studies are needed to test this concept. First, they should compare HF prediction by AI evaluated ECG with PREVENT-HF, and with the two combined, as the small Feasibility of the Implementation of Tools for Heart Failure Risk Prediction (FIT-HF) pilot study did for a conventional risk equation(45). Second, they should extend follow-up with repeated ECGs to evaluate AI evaluated ECG for monitoring. Finally, the same concept should be tested for other preventive therapies, such as SGLT2 inhibitors, in addition to BP lowering.

This study has several limitations. First, it was a post hoc analysis: neither trial was designed to evaluate ECG-Flow-HF, and the analyses of the score were not part of either trial’s pre-specified plan. Second, the association between change in the score and subsequent HF is observational, because treatment was randomized but the change in the score was not. Our findings show that the change in the score carries prognostic information beyond BP, PREVENT-HF, ECG LVH and cardiac biomarkers. They do not show that lowering the score itself prevents HF, and the score cannot yet be regarded as a validated surrogate endpoint. Third, the number of HF events after the 2-year ECG was modest, and follow-up after that ECG was short, particularly in SPRINT, where the intervention was stopped early. This limited the precision of the subgroup, within-arm and risk-category analyses. Fourth, the analyses of change required a follow-up ECG. Participants who died, developed HF or had no ECG recorded by 2 years could not contribute, which may have introduced selection bias. Results were consistent after inverse-probability weighting, multiple imputation with a tipping-point analysis and a worst-rank analysis, but these methods cannot fully exclude such bias. Fifth, the two trials differed in several respects. The definition of HF was not identical, and intensive treatment reduced HF in SPRINT but not significantly in ACCORD-BP. NT-proBNP and high-sensitivity troponin were available only in SPRINT, so the comparison with, and adjustment for, cardiac biomarkers rest on a single trial. In ACCORD-BP, a baseline ECG suitable for analysis was available in 86% of participants. Sixth, we could not determine which cardiac changes underlie the change in the score, because neither trial performed serial cardiac imaging in most participants. Finally, both trials enrolled adults with hypertension and high cardiovascular risk and compared two SBP targets. Whether the findings apply to lower-risk or normotensive individuals, to other preventive treatments such as SGLT2 inhibitors, or to ECGs recorded with other devices in routine practice is unknown. Whether using the score to guide treatment improves outcomes needs to be tested prospectively.

## Conclusion

Intensive BP lowering slowed the rise in HF risk estimated by ECG-Flow-HF, an AI model applied to the standard 12-lead ECG. Changes in this risk over time were associated with subsequent HF, independent of baseline risk and established markers. In contrast, changes in BP, PREVENT-HF and eGFR were not. These findings support extending HF risk estimation from selecting patients for prevention to monitoring their response to treatment. Because the ECG is inexpensive, widely available and already recommended for patients with hypertension, AI-derived ECG risk estimation may offer a scalable way to monitor whether HF prevention is working. Prospective studies are needed to confirm whether risk-guided monitoring improves outcomes.

## Declarations

### Data availability

Action to Control Cardiovascular Risk in Diabetes (ACCORD) and Systolic Blood Pressure Intervention Trial (SPRINT) data are available to approved researchers through the National Heart, Lung, and Blood Institute (NHLBI) BioData Catalyst and the database of Genotypes and Phenotypes (dbGaP; phs003562.v1.p1; phs003551.v1.p1; phs003483.v2.p1;phs003566.v1.p1). Access was granted to Seyed Reza Mirjalili under request number 45708, entitled “Effect of Intensive Blood Pressure Lowering on a Deep-Learning Electrocardiogram Estimate of Heart Failure Risk, and Its Use to Target Treatment, in the SPRINT and ACCORD Blood Pressure Trials.” The authors are not permitted to share individual-level data.

### Code availability

The development record of ECG-Flow-HF (the code for cohort construction, model training and internal validation in the Harvard–Emory ECG Database (HEEDB), and the analysis notebook of this study) is kept in a private GitHub repository: https://github.com/Rezamrj/ECG-Flow-HF-Records. The repository is not public; requests for access can be addressed to the authors.

## Acknowledgment

This work was prepared using ACCORD and SPRINT Research Materials obtained from the NHLBI BioData Catalyst and does not necessarily reflect the opinions or views of the ACCORD or SPRINT authors or the NHLBI.

## Ethics approval and consent to participate

According to the University of Liverpool Central Research Ethics Committee, the secondary analysis of de-identified data does not require institutional ethical approval.

## Author contributions

Seyed Reza Mirjalili conceived and designed the study, obtained access to the data, performed the analyses, drafted the manuscript and revised it in response to the co-authors’ comments. Zahra Heidari Meybodi participated in data analysis evaluation and reviewing the manuscript, Gregory Y.H. Lip and Rajiv Sankaranarayanan critically reviewed the manuscript and provided comments. All authors approved the final version.

## AI disclosure

An AI language model (ChatGPT) was used solely for language editing; the authors reviewed all text and take full responsibility for the content.

## Abbreviations

ACCORD: Action to Control Cardiovascular Risk in Diabetes
ACCORD-BP: blood pressure trial of ACCORD
AI: artificial intelligence
ANCOVA: analysis of covariance
ASCVD: atherosclerotic cardiovascular disease
BP: blood pressure
CI: confidence interval
CVD: cardiovascular disease
ECG: electrocardiogram
eGFR: estimated glomerular filtration rate
FIT-HF: Feasibility of the Implementation of Tools for Heart Failure Risk Prediction
HF: heart failure
HR: hazard ratio
IQR: interquartile range
LVEF: left ventricular ejection fraction
LVH: left ventricular hypertrophy
MESA: Multi-Ethnic Study of Atherosclerosis
NHLBI: National Heart, Lung, and Blood Institute
NRI: net reclassification improvement
NT-proBNP: N-terminal pro-B-type natriuretic peptide
O/E: observed-to-expected
PREVENT: Predicting Risk of Cardiovascular Disease EVENTs
PREVENT-HF: heart failure model of the PREVENT equations
QTc: corrected QT interval
RCT: randomized controlled trial
SBP: systolic blood pressure
SD: standard deviation
SGLT2: sodium–glucose cotransporter 2
SPRINT: Systolic Blood Pressure Intervention Trial
TRIPOD+AI: Transparent Reporting of a multivariable prediction model for Individual Prognosis Or Diagnosis, updated for artificial intelligence
UACR: urine albumin-to-creatinine ratio
WATCH-DM: heart failure risk score for people with type 2 diabetes

