## Supplementary Materials for "ECG-Flow-HF as a Scalable Marker of Response to Blood-Pressure Lowering for Heart Failure Prevention: A Post-Hoc Analysis of the SPRINT and ACCORD-BP Trials"

Preprint – not peer reviewed

#### Contents

- **Supplementary Methods** **3**
  - ECG-Flow-HF model 3
    - Data Sources 3
    - ECG Preprocessing and Cross-Cohort Harmonization 3
    - Model Architecture and Training 4
  - Additional methods 4
    - Trial designs and participants 4
    - Heart failure outcome definitions 5
    - Calibrated risk and the ECG-Flow-HF score 5
    - Linking ECG recordings to study visits 5
    - Comparator markers 6
    - Statistical analysis: additional details 6
    - Additional definitions and analyses 7
  - Supplementary references 7
- **Supplementary Tables** **8**
- **Supplementary Figures** **30**

### Supplementary Methods

#### ECG-Flow-HF model

##### Data Sources

Model development, internal validation, and hold-out testing used the Harvard–Emory ECG Database (HEEDB)[5], a repository of approximately ten million 12-lead electrocardiograms (ECGs) acquired during routine clinical care at Massachusetts General Hospital (Harvard site; ~1.8 million patients) and Emory University Hospital (Emory site; ~350,000 patients), with linked International Classification of Diseases (ICD)-9 and ICD-10 diagnostic codes.

Heart failure (HF) cases were identified by the presence of at least one HF diagnostic code at either site: ICD-9 428.x and the hypertensive heart disease codes with HF (402.01, 402.11, 402.91, 404.01, 404.03, 404.11, 404.13, 404.91, 404.93), and ICD-10 I50.x, I11.0, I13.0, and I13.2. The index date was defined as the earliest recorded occurrence of any qualifying code. To ensure that the model learned pre-clinical rather than peri-diagnostic signal, ECGs were eligible only if acquired between 2-15 years before the index date; the 2-year blanking period excluded recordings obtained during the diagnostic work-up. Controls were patients with no HF code at any point in their record. Because controls have no diagnosis date, a pseudo-index date was defined as the date of the patient's last ECG, and the identical 2-to-15-year eligibility window was applied relative to that date so that case and control ECGs were sampled from equivalent positions in the patient record. In both arms, patients were required to have an ECG record spanning at least 2 years and at least one eligible ECG. Applying these criteria yielded 39,157 HF cases (Harvard 30,360; Emory 8,797) with 503,453 eligible ECGs and a control pool of 578,914 patients. Controls were matched to cases within site by patient-level propensity-score matching using logistic regression on mean age at ECG acquisition, sex, race, and mean ECG acquisition year, with 1:5 nearest-neighbor matching and a caliper of 0.2 standard deviations (SDs) of the logit propensity score. The matched cohort comprised 35,542 cases and 176,750 controls. For each case, up to 25 eligible ECGs were retained; for each control, up to five ECGs closest to the pseudo-index date were retained, giving 938,380 ECGs in total. The cohort was partitioned into training, validation, and test sets by a patient-level 70/15/15 split stratified by site and case status, with an explicit check that no patient appeared in more than one partition (training 657,611 ECGs; validation 140,543; test 140,226). Complete data on matching covariates, waveform files, and outcome labels were required; no imputation was performed. Sample size was determined by the number of eligible patients in the source database rather than a formal power calculation, as no established sample-size methodology exists for high-dimensional waveform models.

HF subtype labels were derived for a secondary prediction task. Patients whose HF coding included systolic HF (ICD-10 I50.2x; ICD-9 428.2x) but not diastolic HF were labelled as reduced-ejection-fraction (HFrEF) phenotype, and those coded for diastolic HF (I50.3x; 428.3x) but not systolic HF as preserved-ejection-fraction (HFpEF) phenotype (9,184 and 11,001 patients in the matched cohort, respectively). Patients coded for both, for combined HF only, or for unspecified HF only and all controls carried no subtype label, and their subtype loss contribution was masked during training. We note explicitly that these ICD-based labels are proxies for the echocardiographic phenotype.

##### ECG Preprocessing and Cross-Cohort Harmonization

A shared, fixed preprocessing pipeline was applied identically to every recording in every cohort, without any statistics estimated from the data. Waveforms were resampled to 500 Hz by fast-Fourier-transform resampling to 5,000 samples per lead, and the eight independent leads (I, II, V1–V6) were retained, the remaining four being linear combinations of leads I and II. To harmonize sources by physics rather than by data-derived scaling, all recordings were first converted to physical microvolts using the device gain documented in each file's metadata, then filtered with a fixed fourth-order zero-phase Butterworth band-pass of 0.5–40 Hz and finally divided by a fixed constant of 1,000 (so that 1 mV corresponds to 1.0). This procedure preserves absolute voltage, which is itself clinically informative in HF. Because gains are device constants, the filter is fixed, and the scale is constant, no information from validation, test, or Action to Control Cardiovascular Risk in Diabetes (ACCORD) or Systolic Blood Pressure Intervention Trial (SPRINT) data can enter the transform, and the harmonization is free of leakage by construction.

##### Model Architecture and Training

The model was built on ECGFlow[6], a one-dimensional vision transformer (patch size 50, embedding dimension 800, 12 blocks; 92.7 million parameters) pretrained as a masked autoencoder on 800,035 unlabeled 12-lead ECGs from MIMIC-IV-ECG[7]. The encoder's 800-dimensional pooled representation fed two task-specific heads: a survival head (linear, 800→15) producing one hazard logit per yearly interval, and a subtype head (linear, 800→1) producing an HFrEF-phenotype logit. The joint loss was the discrete-time survival negative log-likelihood plus 0.4 times a binary cross-entropy on the subtype logit, the latter evaluated only on observations with a subtype label. The patch-embedding layer and the first eight transformer blocks were frozen, leaving the upper four blocks and both heads trainable (30.9 million parameters, 33.3%). The model was optimized with AdamW (peak learning rate $3 \times 10^{-5}$, weight decay $10^{-4}$) under a one-cycle schedule with 10% warm-up, batch size 128, and bfloat16 mixed precision, for eight epochs. Validation Harrell's C-index was computed after each epoch, and the best-performing checkpoint (epoch 7) was retained.

#### Additional methods

##### Trial designs and participants

SPRINT (NCT01206062) was an open-label randomized controlled trial (RCT) conducted at 102 clinical sites in the United States, including Puerto Rico. Between November 2010 and March 2013, the trial enrolled 9,361 adults aged ≥50 years with systolic blood pressure (SBP) of 130–180 mmHg and elevated cardiovascular risk (S1, S2). Participants were eligible if they had at least one of the following: clinical or subclinical cardiovascular disease (CVD) other than stroke; chronic kidney disease with an estimated glomerular filtration rate (eGFR) of 20 to <60 mL/min/1.73 $m^2$; a 10-year Framingham cardiovascular risk of ≥15%; or age ≥75 years. Individuals with diabetes, prior stroke, or dementia were excluded, as were those with symptomatic HF in the previous 6 months or a left ventricular ejection fraction (LVEF) <35% (S1, S2). Participants were randomized 1:1, with randomization stratified by clinical site. Participants and study staff were aware of treatment assignments, whereas outcome adjudicators were blinded. The intervention was stopped on August 20, 2015, after a median follow-up of 3.26 years, following evidence that intensive treatment reduced the primary composite cardiovascular outcome (hazard ratio [HR], 0.75; 95% confidence interval [CI], 0.64–0.89) (S2). An observational post-intervention period followed, during which each participant attended one close-out visit; follow-up continued through July 29, 2016 (S3). The institutional review board at each site approved the study, and all participants provided written informed consent (S1, S2).

ACCORD (NCT00000620) was a multicenter RCT conducted at 77 sites in the United States and Canada (S4, S5). Recruitment occurred in two phases: a vanguard phase from January to June 2001 and a main phase from February 2003 to October 2005. The trial enrolled 10,251 adults with type 2 diabetes and a glycated hemoglobin (HbA1c) level ≥7.5%. Eligible participants were aged 40–79 years and had established CVD or were aged 55–79 years and had evidence of atherosclerosis, albuminuria, left ventricular hypertrophy, or at least two additional cardiovascular risk factors (S4, S5). ACCORD used a double 2 × 2 factorial design. All participants were randomized to intensive glucose-lowering therapy (target HbA1c <6.0%) or standard therapy (target, 7.0–7.9%). In addition, 4,733 participants entered the blood pressure (BP) trial (ACCORD-BP), while the remaining 5,518 entered the lipid trial, which compared simvastatin plus fenofibrate with simvastatin plus placebo (S4, S5). Eligibility for the BP trial required an SBP of 130–180 mmHg while taking three or fewer antihypertensive medications and 24-hour urinary protein excretion <1.0 g (S6). The protocol was approved by the institutional review board or ethics committee at each participating center and by a review panel at the National Heart, Lung, and Blood Institute. All participants provided written informed consent (S4, S5). The intensive glucose-lowering intervention was stopped in February 2008, after a mean of 3.5 years, because all-cause mortality was higher in the intensive-treatment group (HR, 1.22; 95% CI, 1.01–1.46) (S7). Participants in that group were transitioned to standard glycemic therapy, while the BP trial continued to its planned end in June 2009, with a mean follow-up of 4.7 years (S6). Intensive BP lowering did not significantly reduce the primary composite cardiovascular outcome (HR, 0.88; 95% CI, 0.73–1.06).

#### Heart failure outcome definitions

In SPRINT, the outcome was acute decompensated HF, defined as a hospitalization or emergency department visit requiring diuretic or inotropic infusion for a clinical syndrome involving multiple signs and symptoms of cardiac decompensation and impaired pump function. Supporting symptoms included new or worsening dyspnea, peripheral edema, orthopnea, and paroxysmal nocturnal dyspnea. Supporting findings included hypoxia, pulmonary rales, pulmonary vascular congestion on chest radiography, natriuretic peptide levels above the diagnostic threshold, and reduced LVEF or diastolic dysfunction. No single finding was sufficient to establish the diagnosis. For events managed only in the emergency department, documentation of intravenous loop diuretic or inotropic treatment and a response to therapy was also required (S8). The main analysis used HF events that occurred during the randomized intervention period (through August 20, 2015) in the final SPRINT data set; sensitivity analyses used the HF events in the data set of the 2015 primary publication (S2) and all HF events through the end of the post-intervention period (July 29, 2016).

In ACCORD-BP, the outcome was fatal or nonfatal HF, defined as HF hospitalization or death due to HF. This was a prespecified secondary outcome, ascertained prospectively at scheduled visits, with telephone follow-up for participants who missed a visit. HF hospitalization required documented clinical and radiologic evidence of HF and congestion. HF death required clinical, radiologic, or postmortem evidence of HF without evidence of an acute ischemic event. An independent committee, blinded to treatment assignment, adjudicated events using prespecified criteria (S6).

#### Calibrated risk and the ECG-Flow-HF score

As ECG-Flow-HF was developed using a 1:5 case–control design, its raw output does not represent an absolute probability of developing HF. Rather, it provides a relative score that enables discrimination between individuals at different levels of risk. To convert this score into an absolute risk estimate suitable for population-based applications, we previously used the Multi-Ethnic Study of Atherosclerosis (MESA) cohort to derive a recalibration equation. In the present study, we applied this previously established recalibration equation, without modification or further adjustment using ACCORD or SPRINT data, to assess the model's calibration in the ACCORD and SPRINT population.

$$\text{Calibrated Risk} = 1 - \exp\left(-\exp\left(A + B \times \ln\left(-\ln\left(1 - \text{raw risk}\right)\right)\right)\right)$$

| Model output | A | B |
| --- | --- | --- |
| 10-year risk of heart failure | −2.1893 | 1.9330 |
| 5-year risk of heart failure | −0.5594 | 1.6273 |

A and B are the coefficients of the recalibration equation for each model output, derived previously in MESA; raw risk is the uncalibrated model output, expressed as a proportion.

#### Linking ECG recordings to study visits

In the public-use data of both trials, the digital ECG files carry the participant identifier and the calendar year of the recording but not the visit, whereas the tables of the ECG reading center give the study day (SPRINT) or visit (ACCORD) together with the measured intervals. Recordings were therefore linked to reading-center records within each participant.

In SPRINT, each recording was matched to its reading-center record by calendar year and QRS duration; 24,021 of 24,269 scored recordings (99.0%) were linked to a study day. The baseline ECG was the recording closest to randomization between 120 days before and 45 days after randomization, and the 2-year and 4-year ECGs were the recordings closest to 730 and 1,461 days within windows of 548–913 and 1,278–1,644 days.

In ACCORD-BP, recordings were assigned to the scheduled visits (baseline, 24, 48 and 72 months, and exit) jointly within each participant, by choosing the assignment with the greatest agreement in heart rate, QRS duration, QT and corrected QT (QTc) that kept the calendar years in visit order; 17,885 of 18,671 scored recordings (95.8%) were linked, 15,057 with at least three of the four measurements agreeing and 2,828 by visit order alone. The baseline ECG was the recording assigned to the baseline visit, and the 2-year and 4-year ECGs were those assigned to the 24-month and 48-month visits. The links were checked against measurements that were not used for matching (PR interval and the P, QRS and T axes), which agreed in 88% of linked pairs and in 37% of deliberately mismatched pairs of the same participant. An analysis restricted to links confirmed by measurements is shown in Supplementary Table S5.

#### Comparator markers

Conventional ECG measures were the standard measurements of each trial ECG (Cornell voltage, Cornell product, QRS duration, heart rate, PR and QTc intervals and, in SPRINT, Sokolow-Lyon voltage); ECG left ventricular hypertrophy was defined by Cornell or Sokolow-Lyon criteria as coded by the ECG reading center. PREVENT-HF 10-year risk was calculated with the base model (age, sex, SBP, diabetes, current smoking, body-mass index, eGFR and antihypertensive treatment) and was recalculated at follow-up with the values measured at that visit; eGFR was calculated with the Chronic Kidney Disease Epidemiology Collaboration (CKD-EPI) 2021 creatinine equation. The WATCH-DM score was calculated in ACCORD-BP. N-terminal pro-B-type natriuretic peptide (NT-proBNP) and high-sensitivity troponin I were available in SPRINT at baseline and 12 months and were log-transformed, as was the urine albumin-to-creatinine ratio. Cardiac magnetic resonance measures came from the SPRINT-HEART substudy (baseline and 18 months). For comparisons between markers, each marker was expressed in units of its own baseline SD.

#### Statistical analysis: additional details

*Effect of treatment on the score.* The primary analysis of covariance was repeated with additional baseline covariates; after excluding ECGs recorded after an HF event; after excluding participants with HF or atrial fibrillation or flutter at baseline; and with additional adjustment for changes in heart rate, PR and QTc intervals, serum potassium, number of antihypertensive drug classes, and ECG voltage. To assess potential bias from missing year-2 ECGs, we compared participants with and without an available ECG. We then used three approaches: (1) inverse-probability weighting, with stabilized weights based on the estimated probability of having a year-2 ECG and truncated at the 1st and 99th percentiles, so that participants with available ECGs represented those without; (2) multiple imputation using 30 imputed data sets, followed by a tipping-point analysis to assess how much worse the missing values in the intensive-treatment group would need to be to eliminate the observed effect; and (3) a worst-rank analysis, assigning the worst possible score change to participants who died or developed HF before the year-2 ECG. In ACCORD-BP, glycemia-trial assignment served as a negative control because intensive glucose lowering was not expected to affect the score in the same way as intensive BP lowering. The treatment effect was also estimated in subgroups defined by age, sex, race, prior CVD, chronic kidney disease, baseline SBP, baseline ECG-Flow-HF score and risk category, and ECG left ventricular hypertrophy, with tests of treatment-by-subgroup interaction; these analyses were exploratory and were not adjusted for multiple comparisons.

*Baseline score and incident HF.* In sensitivity analyses of the Cox models, the Fine–Gray subdistribution hazards model was used to account for death as a competing event, and restricted cubic splines were used to assess whether the association was linear. Calibration was assessed by comparing mean predicted risk with the observed cumulative incidence of HF, estimated using the Aalen–Johansen method to account for competing death.

*Change in the score and subsequent HF.* In nested models at the landmark, we compared the baseline score, the 2-year score, and both scores together to assess whether the more recent ECG added prognostic information. In addition to changes in risk category, a change greater than 0.5 baseline SD was examined as an alternative definition of change. Because category changes may depend on the starting risk, these analyses were adjusted for the baseline score. We also analyzed all available ECGs using time-updated Cox models, allowing each participant's score to change when a new ECG was recorded. In a lagged analysis, each updated score contributed to the model only from 6 months after the corresponding ECG, reducing the possibility that changes associated with early, undiagnosed HF would inflate the observed association through reverse causation.

*Added value of the change.* For each comparator marker, the gain in the C statistic was estimated by adding its change to a model that contained its baseline value and the covariates (age, sex, Black race,

SBP, eGFR, prior CVD and randomized treatment arm, with glycemia-trial assignment in ACCORD-BP). For head-to-head comparisons, the change in ECG-Flow-HF and the change in the comparator were each added to a model that contained the baseline values of both markers and the same covariates, in the same participants. The categorical net reclassification improvement was based on Kaplan–Meier event probabilities; we compared updated 2-year risk with baseline risk and with PREVENT-HF risk and reported it separately for participants with and without events. We also estimated the percentage reduction in HF associated with each 1-percentage-point reduction in predicted risk at 2 years relative to baseline, each 10% and 50% relative reduction in predicted risk, and each 0.5-SD reduction in score. We assessed the calibration-of-change slope to determine whether these changes could be interpreted at face value and used a spline of score change to test for nonlinearity.

##### Additional definitions and analyses

In competing-risk analyses (Fine–Gray models and Aalen–Johansen estimates), the competing event was death without HF. Models were fitted only when at least 20 HF events were available. The standardized response mean of a marker was its treatment effect divided by the SD of its change in the standard-treatment arm. Head-to-head comparisons of ECG-Flow-HF with each comparator were restricted to participants in whom both were measured at baseline and follow-up. CIs for C statistics, differences in C statistics and net reclassification improvement were obtained from 500 bootstrap resamples, and the permutation test of the treatment effect used 1,000 permutations of treatment assignment within randomization strata.

### Supplementary Tables

In all supplementary tables and figures, SPRINT is the Systolic Blood Pressure Intervention Trial and ACCORD-BP is the blood pressure trial of the Action to Control Cardiovascular Risk in Diabetes study. The other abbreviations are defined below each table and figure.

**Table S1.** Availability of scored ECGs by trial and randomized arm

| | **SPRINT** | | **ACCORD-BP** | |
|---|---|---|---|---|
| | **Standard** | **Intensive** | **Standard** | **Intensive** |
| **A. Scored ECGs by scheduled time point, n (% of randomized)** | | | | |
| Randomized | 4,683 | 4,678 | 2,371 | 2,362 |
| Baseline ECG | 4,515 (96.4%) | 4,525 (96.7%) | 2,065 (87.1%) | 2,013 (85.2%) |
| 2-year ECG | 3,771 (80.5%) | 3,827 (81.8%) | 1,926 (81.2%) | 1,877 (79.5%) |
| 4-year ECG, during the intervention | 708 (15.1%) | 748 (16.0%) | 1,484 (62.6%) | 1,432 (60.6%) |
| 4-year ECG, including the post-intervention period | 2,690 (57.4%) | 2,723 (58.2%) | — | — |
| Last ECG during the intervention | 3,852 (82.3%) | 3,901 (83.4%) | 2,165 (91.3%) | 2,121 (89.8%) |
| First ECG after the intervention ended | 2,831 (60.5%) | 2,835 (60.6%) | — | — |
| Baseline and 2-year ECG (primary treatment-effect analysis) | 3,680 (78.6%) | 3,728 (79.7%) | 1,739 (73.3%) | 1,669 (70.7%) |
| Years from randomization to the 2-year ECG, median (IQR) | 2.01 (1.99–2.05) | 2.01 (1.99–2.05) | 2.00 (2.00–2.00) | 2.00 (2.00–2.00) |

*Scored ECGs are recordings that passed the quality-control criteria of ECG-Flow-HF and were linked to a study visit (Supplementary Methods). In SPRINT, the 2-year and 4-year ECGs were the recordings closest to 730 and 1,461 days after randomization within windows of 548–913 and 1,278–1,644 days; in ACCORD-BP they were the recordings of the 24-month and 48-month visits. The SPRINT intervention ended on 20 August 2015, so few participants reached the 4-year visit during the intervention. — not applicable (ACCORD-BP had no post-intervention ECGs in this analysis).*

*ECG, electrocardiogram; IQR, interquartile range.*

**Table S2.** Characteristics of SPRINT participants included in and excluded from the primary treatment-effect analysis, by randomized arm

| | Standard treatment | | | Intensive treatment | | |
|---|---|---|---|---|---|---|
| **Characteristic** | **Not included** | **Included** | **SMD** | **Not included** | **Included** | **SMD** |
| Participants, n | 1,003 | 3,680 | — | 950 | 3,728 | — |
| Age, years, mean (SD) | 68.2 (10.1) | 67.8 (9.3) | −0.04 | 68.1 (9.9) | 67.9 (9.2) | −0.03 |
| Age ≥75 years, n (%) | 300 (29.9%) | 1,019 (27.7%) | −0.05 | 280 (29.5%) | 1,037 (27.8%) | −0.04 |
| Female, n (%) | 354 (35.3%) | 1,294 (35.2%) | 0.00 | 374 (39.4%) | 1,310 (35.1%) | −0.09 |
| Black race, n (%) | 320 (31.9%) | 1,173 (31.9%) | 0.00 | 312 (32.8%) | 1,142 (30.6%) | −0.05 |
| Prior cardiovascular disease, n (%) | 225 (22.4%) | 712 (19.3%) | −0.08 | 184 (19.4%) | 756 (20.3%) | 0.02 |
| Chronic kidney disease (eGFR <60), n (%) | 318 (31.7%) | 998 (27.1%) | −0.10 | 277 (29.2%) | 1,053 (28.2%) | −0.02 |
| Heart failure at baseline, n (%) | 50 (5.0%) | 110 (3.0%) | −0.10 | 37 (3.9%) | 129 (3.5%) | −0.02 |
| Current smoker, n (%) | 151 (15.2%) | 450 (12.2%) | −0.09 | 147 (15.6%) | 492 (13.2%) | −0.07 |
| BMI, $kg/m^2$, mean (SD) | 30.0 (6.0) | 29.8 (5.6) | −0.04 | 29.8 (5.9) | 29.9 (5.8) | 0.01 |
| Systolic BP, mmHg, mean (SD) | 139.6 (15.6) | 139.7 (15.3) | 0.00 | 140.6 (15.9) | 139.4 (15.7) | −0.07 |
| Diastolic BP, mmHg, mean (SD) | 78.0 (11.9) | 78.0 (12.0) | 0.00 | 78.5 (12.6) | 78.2 (11.7) | −0.02 |
| eGFR (CKD-EPI 2021), mL/min/1.73 $m^2$, mean (SD) | 72.2 (20.5) | 73.3 (18.9) | 0.06 | 72.8 (19.7) | 73.4 (19.4) | 0.03 |
| Total cholesterol, mg/dL, mean (SD) | 190.3 (42.2) | 190.0 (40.6) | −0.01 | 190.5 (41.0) | 190.1 (41.5) | −0.01 |
| HDL cholesterol, mg/dL, mean (SD) | 52.6 (15.4) | 52.9 (14.4) | 0.02 | 53.1 (13.9) | 52.9 (14.4) | −0.01 |
| Antihypertensive agents or classes, n, mean (SD) | 1.9 (1.0) | 1.8 (1.0) | −0.09 | 1.8 (1.0) | 1.8 (1.0) | 0.03 |
| Statin, n (%) | 423 (43.1%) | 1,653 (45.2%) | 0.04 | 370 (39.6%) | 1,608 (43.3%) | 0.07 |
| Heart rate, bpm, mean (SD) | 64.1 (11.3) | 62.9 (10.7) | −0.10 | 64.5 (11.4) | 62.8 (10.6) | −0.15 |
| QRS duration, ms, mean (SD) | 95.6 (19.5) | 95.5 (18.7) | −0.01 | 94.5 (19.9) | 95.2 (18.7) | 0.04 |
| Cornell voltage, $\mu$V, mean (SD) | 1562.5 (717.2) | 1553.6 (656.2) | −0.01 | 1517.9 (676.3) | 1545.5 (670.6) | 0.04 |
| ECG LVH, n (%) | 181 (21.9%) | 698 (19.3%) | −0.07 | 145 (18.4%) | 693 (18.9%) | 0.01 |
| NT-proBNP, pg/mL, median [IQR] | 118.8 [58.5–267.8] | 103.1 [53.9–204.0] | −0.19 | 113.8 [59.1–239.4] | 110.0 [56.1–225.9] | −0.13 |
| hs-troponin I, ng/L, median [IQR] | 4.2 [2.7–7.3] | 4.0 [2.7–6.3] | −0.05 | 4.1 [2.6–6.8] | 4.1 [2.7–6.9] | 0.02 |
| PREVENT-HF 10-year risk, %, median [IQR] | 9.9 [5.6–17.7] | 9.2 [5.4–15.8] | −0.12 | 9.5 [5.5–17.2] | 9.4 [5.5–16.4] | −0.07 |
| ECG-Flow-HF raw 5-year output, %, median [IQR] | 12.5 [7.4–21.4] | 11.6 [6.9–18.7] | −0.15 | 12.5 [7.5–20.1] | 11.5 [6.8–18.5] | −0.11 |
| ECG-Flow-HF calibrated 5-year risk, %, median [IQR] | 2.1 [0.9–5.5] | 1.9 [0.8–4.3] | −0.16 | 2.1 [0.9–4.9] | 1.9 [0.8–4.2] | −0.10 |
| ECG-Flow-HF raw 10-year output, %, median [IQR] | 49.3 [34.9–67.6] | 47.4 [33.5–63.0] | −0.11 | 49.3 [34.8–65.4] | 47.1 [32.7–62.7] | −0.10 |
| ECG-Flow-HF calibrated 10-year risk, %, median [IQR] | 5.2 [2.2–13.2] | 4.7 [2.0–10.5] | −0.15 | 5.2 [2.1–11.8] | 4.6 [1.9–10.3] | −0.09 |

*Included: randomized participants with a scored baseline ECG and a scored 2-year ECG. Not included: all other randomized participants; for these, ECG variables and ECG-Flow-HF risk refer to those with a baseline ECG. Values are mean (SD), n (%) or median [IQR]. SMD, standardized mean difference (included minus not included, in pooled-SD units); absolute values below 0.10 are usually taken to indicate a negligible difference.*

*BMI, body-mass index; BP, blood pressure; CKD-EPI, Chronic Kidney Disease Epidemiology Collaboration; ECG, electrocardiogram; eGFR, estimated glomerular filtration rate (CKD-EPI 2021); HDL, high-density lipoprotein; IQR, interquartile range; LVH, left ventricular hypertrophy; hs-troponin I, high-sensitivity troponin I; NT-proBNP, N-terminal pro-B-type natriuretic peptide; SD, standard deviation.*

**Table S3.** Characteristics of ACCORD-BP participants included in and excluded from the primary treatment-effect analysis, by randomized arm

| | Standard treatment | | | Intensive treatment | | |
|---|---|---|---|---|---|---|
| **Characteristic** | **Not included** | **Included** | **SMD** | **Not included** | **Included** | **SMD** |
| Participants, n | 632 | 1,739 | — | 693 | 1,669 | — |
| Age, years, mean (SD) | 62.8 (6.4) | 62.7 (6.9) | 0.00 | 63.1 (6.4) | 62.6 (6.7) | −0.08 |
| Age ≥75 years, n (%) | 32 (5.1%) | 108 (6.2%) | 0.05 | 38 (5.5%) | 76 (4.6%) | −0.04 |
| Female, n (%) | 317 (50.2%) | 813 (46.8%) | −0.07 | 362 (52.2%) | 766 (45.9%) | −0.13 |
| Black race, n (%) | 187 (29.6%) | 393 (22.6%) | −0.16 | 204 (29.4%) | 343 (20.6%) | −0.21 |
| Prior cardiovascular disease, n (%) | 213 (33.7%) | 576 (33.1%) | −0.01 | 252 (36.4%) | 552 (33.1%) | −0.07 |
| Chronic kidney disease (eGFR <60), n (%) | 74 (11.8%) | 162 (9.4%) | −0.08 | 84 (12.2%) | 156 (9.4%) | −0.09 |
| Heart failure at baseline, n (%) | 35 (5.5%) | 59 (3.4%) | −0.10 | 43 (6.2%) | 66 (4.0%) | −0.10 |
| Current smoker, n (%) | 84 (13.3%) | 228 (13.1%) | −0.01 | 92 (13.3%) | 222 (13.3%) | 0.00 |
| BMI, $kg/m^2$, mean (SD) | 32.3 (5.5) | 32.0 (5.3) | −0.04 | 31.9 (5.6) | 32.3 (5.6) | 0.06 |
| Systolic BP, mmHg, mean (SD) | 139.7 (16.4) | 139.2 (15.2) | −0.03 | 139.7 (16.9) | 138.7 (15.8) | −0.06 |
| Diastolic BP, mmHg, mean (SD) | 76.0 (11.1) | 76.0 (9.9) | 0.00 | 75.9 (10.6) | 75.9 (10.6) | 0.00 |
| eGFR (CKD-EPI 2021), mL/min/1.73 $m^2$, mean (SD) | 84.5 (17.7) | 85.9 (17.1) | 0.08 | 83.1 (18.2) | 86.6 (17.5) | 0.20 |
| Total cholesterol, mg/dL, mean (SD) | 192.1 (44.4) | 191.2 (44.4) | −0.02 | 194.6 (44.9) | 193.9 (45.2) | −0.01 |
| HDL cholesterol, mg/dL, mean (SD) | 47.7 (15.5) | 46.0 (13.5) | −0.12 | 46.8 (14.0) | 45.8 (12.9) | −0.07 |
| Antihypertensive agents or classes, n, mean (SD) | 1.6 (1.1) | 1.7 (1.1) | 0.06 | 1.7 (1.1) | 1.7 (1.1) | −0.03 |
| Statin, n (%) | 395 (63.0%) | 1,161 (67.1%) | 0.09 | 421 (61.2%) | 1,088 (65.3%) | 0.09 |
| Intensive glycaemia arm, n (%) | 321 (50.8%) | 872 (50.1%) | −0.01 | 371 (53.5%) | 807 (48.4%) | −0.10 |
| Heart rate, bpm, mean (SD) | 71.2 (11.7) | 69.7 (11.5) | −0.13 | 70.3 (11.4) | 69.9 (11.9) | −0.04 |
| QRS duration, ms, mean (SD) | 93.3 (18.4) | 94.5 (17.8) | 0.07 | 94.6 (17.7) | 93.9 (16.5) | −0.04 |
| Cornell voltage, $\mu$V, mean (SD) | 1463.0 (629.0) | 1472.3 (587.7) | 0.01 | 1567.7 (633.1) | 1446.1 (589.9) | −0.20 |
| ECG LVH, n (%) | 18 (6.2%) | 126 (8.1%) | 0.07 | 37 (12.2%) | 86 (5.7%) | −0.23 |
| PREVENT-HF 10-year risk, %, median [IQR] | 11.7 [8.3–15.8] | 11.6 [8.4–15.6] | −0.01 | 11.8 [8.8–15.9] | 11.7 [8.5–15.9] | −0.04 |
| WATCH-DM score, median [IQR] | 10.0 [8.0–12.0] | 10.0 [8.0–12.0] | −0.03 | 10.0 [8.8–12.0] | 10.0 [8.0–12.0] | −0.04 |
| ECG-Flow-HF raw 5-year output, %, median [IQR] | 14.8 [9.0–22.7] | 13.5 [8.4–20.8] | −0.09 | 13.5 [8.4–22.7] | 13.2 [8.2–20.6] | −0.10 |
| ECG-Flow-HF calibrated 5-year risk, %, median [IQR] | 2.9 [1.2–6.1] | 2.4 [1.1–5.2] | −0.07 | 2.4 [1.1–6.1] | 2.3 [1.0–5.1] | −0.10 |
| ECG-Flow-HF raw 10-year output, %, median [IQR] | 53.9 [39.0–67.7] | 51.1 [36.9–65.3] | −0.08 | 51.2 [36.4–68.5] | 50.6 [36.7–65.1] | −0.07 |
| ECG-Flow-HF calibrated 10-year risk, %, median [IQR] | 6.6 [2.8–13.2] | 5.7 [2.5–11.7] | −0.07 | 5.7 [2.4–13.8] | 5.5 [2.4–11.6] | −0.08 |

*Included: randomized participants with a scored baseline ECG and a scored 2-year ECG. Not included: all other randomized participants; for these, ECG variables and ECG-Flow-HF risk refer to those with a baseline ECG. Values are mean (SD), n (%) or median [IQR]. SMD, standardized mean difference (included minus not included, in pooled-SD units); absolute values below 0.10 are usually taken to indicate a negligible difference.*

*BMI, body-mass index; BP, blood pressure; CKD-EPI, Chronic Kidney Disease Epidemiology Collaboration; ECG, electrocardiogram; eGFR, estimated glomerular filtration rate (CKD-EPI 2021); HDL, high-density lipoprotein; IQR, interquartile range; LVH, left ventricular hypertrophy; hs-troponin I, high-sensitivity troponin I; NT-proBNP, N-terminal pro-B-type natriuretic peptide; SD, standard deviation.*

**Table S4.** Effect of intensive blood-pressure lowering on the ECG-Flow-HF score at each time point, for the 5-year and 10-year outputs

| Time point | n, standard / intensive | Mean change, standard (SD) | Mean change, intensive (SD) | Adjusted difference, SD (95% CI) | P | Relative difference in calibrated HF hazard, % (95% CI) | Difference in calibrated risk, percentage points (95% CI) |
|---|---|---|---|---|---|---|---|
| **5-year output (main analysis): SPRINT** | | | | | | | |
| 2 years (primary) | 3,680 / 3,728 | 0.115 | 0.059 | −0.060 (−0.090 to −0.030) | <0.001 | −7.0 (−10.3 to −3.5) | −0.22 (−0.36 to −0.07) |
| 4 years, during the intervention | 696 / 734 | 0.276 | 0.191 | −0.090 (−0.163 to −0.018) | 0.014 | −10.3 (−17.7 to −2.2) | −0.51 (−0.91 to −0.12) |
| 4 years, including the post-intervention period | 2,625 / 2,649 | 0.237 | 0.155 | −0.082 (−0.120 to −0.045) | <0.001 | −9.4 (−13.4 to −5.2) | −0.33 (−0.54 to −0.13) |
| Last ECG during the intervention | 3,756 / 3,802 | 0.142 | 0.076 | −0.072 (−0.102 to −0.041) | <0.001 | −8.2 (−11.5 to −4.8) | −0.30 (−0.46 to −0.15) |
| First ECG after the intervention ended | 2,760 / 2,756 | 0.228 | 0.152 | −0.079 (−0.116 to −0.042) | <0.001 | −9.0 (−13.0 to −4.9) | −0.28 (−0.48 to −0.08) |
| **5-year output: ACCORD-BP** | | | | | | | |
| 2 years (primary) | 1,739 / 1,669 | 0.107 | 0.017 | −0.098 (−0.144 to −0.052) | <0.001 | −10.5 (−15.0 to −5.7) | −0.55 (−0.78 to −0.33) |
| 4 years | 1,346 / 1,277 | 0.199 | 0.127 | −0.082 (−0.137 to −0.027) | 0.003 | −8.8 (−14.3 to −3.0) | −0.45 (−0.73 to −0.16) |
| Last ECG during the trial | 1,904 / 1,827 | 0.271 | 0.168 | −0.109 (−0.156 to −0.062) | <0.001 | −11.6 (−16.2 to −6.7) | −0.57 (−0.84 to −0.31) |
| **5-year output: pooled (fixed effect)** | | | | | | | |
| 2 years | 10,816 | | | −0.072 (−0.097 to −0.046) | P het 0.18 | −8.1 (−10.8 to −5.4) | −0.32 (−0.44 to −0.20) |
| 4 years | 4,053 | | | −0.085 (−0.129 to −0.041) | P het 0.86 | −9.3 (−13.8 to −4.6) | −0.47 (−0.70 to −0.24) |
| **10-year output: SPRINT** | | | | | | | |
| 2 years (primary) | 3,680 / 3,728 | 0.120 | 0.087 | −0.038 (−0.067 to −0.008) | 0.012 | −4.4 (−7.8 to −1.0) | −0.27 (−0.56 to 0.02) |
| 4 years, during the intervention | 696 / 734 | 0.279 | 0.218 | −0.068 (−0.138 to 0.002) | 0.057 | −7.9 (−15.3 to 0.2) | −0.90 (−1.65 to −0.15) |
| 4 years, including the post-intervention period | 2,625 / 2,649 | 0.241 | 0.181 | −0.061 (−0.097 to −0.024) | 0.001 | −7.0 (−11.1 to −2.8) | −0.50 (−0.89 to −0.11) |
| Last ECG during the intervention | 3,756 / 3,802 | 0.147 | 0.103 | −0.048 (−0.078 to −0.019) | 0.001 | −5.7 (−8.9 to −2.3) | −0.44 (−0.73 to −0.15) |
| First ECG after the intervention ended | 2,760 / 2,756 | 0.231 | 0.177 | −0.057 (−0.093 to −0.021) | 0.002 | −6.7 (−10.6 to −2.6) | −0.39 (−0.77 to −0.01) |
| **10-year output: ACCORD-BP** | | | | | | | |
| 2 years (primary) | 1,739 / 1,669 | 0.127 | 0.055 | −0.078 (−0.124 to −0.033) | <0.001 | −8.5 (−13.1 to −3.7) | −0.91 (−1.34 to −0.48) |
| 4 years | 1,346 / 1,277 | 0.229 | 0.181 | −0.056 (−0.110 to −0.003) | 0.040 | −6.2 (−11.7 to −0.3) | −0.71 (−1.27 to −0.16) |
| Last ECG during the trial | 1,904 / 1,827 | 0.309 | 0.224 | −0.088 (−0.135 to −0.042) | <0.001 | −9.5 (−14.1 to −4.7) | −0.93 (−1.42 to −0.43) |
| **10-year output: pooled (fixed effect)** | | | | | | | |
| 2 years | 10,816 | | | −0.050 (−0.074 to −0.025) | P het 0.14 | −5.8 (−8.5 to −3.0) | −0.47 (−0.70 to −0.23) |
| 4 years | 4,053 | | | −0.061 (−0.103 to −0.018) | P het 0.80 | −6.8 (−11.2 to −2.0) | −0.78 (−1.23 to −0.33) |
| **Annual rate of change, all ECGs during the intervention (SD per year)** | | | | | | | |
| SPRINT, 5-year output | 18,041 ECGs | 0.045 | 0.022 | −0.023 (−0.041 to −0.006) | 0.009 | 51% slower rise | |
| SPRINT, 10-year output | 18,041 ECGs | 0.047 | 0.031 | −0.016 (−0.033 to 0.002) | 0.079 | 33% slower rise | |
| ACCORD-BP, 5-year output | 13,641 ECGs | 0.041 | 0.025 | −0.016 (−0.028 to −0.004) | 0.008 | 39% slower rise | |
| ACCORD-BP, 10-year output | 13,641 ECGs | 0.048 | 0.036 | −0.012 (−0.023 to 0.000) | 0.050 | 24% slower rise | |

*Change from baseline in the ECG-Flow-HF score, in units of the baseline SD of each trial. Adjusted difference (intensive minus standard): analysis of covariance adjusted for the baseline*

*score (and for the randomized glycemia arm in ACCORD-BP), with robust standard errors; negative values favor intensive treatment. The relative difference in calibrated hazard is the same comparison on the calibrated log-hazard scale; the difference in calibrated risk is the comparison of absolute predicted risk at the horizon of each output. Pooled rows: fixed-effect inverse-variance meta-analysis of the two trials; the 4-year pooled estimate uses the SPRINT ECGs recorded during the intervention; P het, Cochran Q test.*

*Annual rate of change: linear regression of the score on time, randomized arm and their interaction using every ECG recorded during the intervention (baseline included; 9,040 participants in SPRINT and 4,078 in ACCORD-BP), with standard errors clustered by participant; columns 3 and 4 give the slope in each arm and column 5 the difference in slope.*

*CI, confidence interval; ECG, electrocardiogram; HF, heart failure; SD, standard deviation.*

**Table S5.** Sensitivity analyses of the effect of intensive blood-pressure lowering on the 2-year change in the ECG-Flow-HF score (5-year output)

| | SPRINT | | | ACCORD-BP | | | Pooled | |
|---|---|---|---|---|---|---|---|---|
| **Analysis** | **n, standard / intensive** | **Difference, SD (95% CI)** | **P** | **n, standard / intensive** | **Difference, SD (95% CI)** | **P** | **Difference, SD (95% CI)** | **P het** |
| **A. Model specification and ECG quality** | | | | | | | | |
| Primary model (adjusted for the baseline score)[a] | 3,680 / 3,728 | −0.060 (−0.090 to −0.030) | <0.001 | 1,739 / 1,669 | −0.098 (−0.144 to −0.052) | <0.001 | −0.072 (−0.097 to −0.046) | 0.18 |
| Randomization strata as fixed effects[b] | 3,680 / 3,728 | −0.060 (−0.090 to −0.031) | <0.001 | 1,739 / 1,669 | −0.097 (−0.143 to −0.051) | <0.001 | −0.071 (−0.096 to −0.046) | 0.19 |
| Adjusted for age, sex, race, CVD, CKD and baseline systolic BP | 3,680 / 3,728 | −0.065 (−0.094 to −0.035) | <0.001 | 1,729 / 1,667 | −0.097 (−0.143 to −0.051) | <0.001 | −0.074 (−0.099 to −0.049) | 0.24 |
| Best technical quality at both ECGs | 3,455 / 3,504 | −0.063 (−0.094 to −0.032) | <0.001 | 1,022 / 974 | −0.092 (−0.152 to −0.032) | 0.003 | −0.069 (−0.097 to −0.042) | 0.40 |
| ECG-to-visit link confirmed by measurements | 3,677 / 3,726 | −0.060 (−0.090 to −0.029) | <0.001 | 1,184 / 1,146 | −0.119 (−0.174 to −0.063) | <0.001 | −0.073 (−0.100 to −0.047) | 0.07 |
| **B. Exclusions** | | | | | | | | |
| Excluding ECGs recorded after incident heart failure | 3,649 / 3,703 | −0.062 (−0.092 to −0.032) | <0.001 | 1,723 / 1,655 | −0.099 (−0.145 to −0.053) | <0.001 | −0.073 (−0.098 to −0.048) | 0.19 |
| Excluding heart failure at baseline | 3,570 / 3,599 | −0.058 (−0.089 to −0.027) | <0.001 | 1,680 / 1,603 | −0.101 (−0.148 to −0.054) | <0.001 | −0.071 (−0.097 to −0.045) | 0.13 |
| Excluding atrial fibrillation or flutter at baseline | 3,408 / 3,411 | −0.064 (−0.096 to −0.033) | <0.001 | 1,722 / 1,653 | −0.097 (−0.143 to −0.050) | <0.001 | −0.075 (−0.101 to −0.049) | 0.26 |
| **C. Other treatment-related changes** | | | | | | | | |
| Adjusted for baseline and change in heart rate | 3,680 / 3,728 | −0.039 (−0.069 to −0.010) | 0.009 | 1,739 / 1,669 | −0.061 (−0.107 to −0.016) | 0.008 | −0.046 (−0.071 to −0.021) | 0.42 |
| Adjusted for baseline and change in heart rate, PR and QTc | 3,570 / 3,605 | −0.040 (−0.069 to −0.010) | 0.008 | 1,709 / 1,638 | −0.060 (−0.106 to −0.015) | 0.009 | −0.046 (−0.070 to −0.021) | 0.45 |
| Adjusted for baseline and change in potassium and BP drug classes | 3,639 / 3,693 | −0.045 (−0.080 to −0.010) | 0.012 | 1,709 / 1,651 | −0.107 (−0.158 to −0.056) | <0.001 | −0.065 (−0.093 to −0.036) | 0.05 |
| Adjusted for baseline and change in ECG voltage and QRS[c] | 3,559 / 3,608 | −0.063 (−0.094 to −0.033) | <0.001 | 1,739 / 1,667 | −0.094 (−0.140 to −0.048) | <0.001 | −0.073 (−0.098 to −0.047) | 0.28 |
| **D. Alternative definitions and inference** | | | | | | | | |
| Alternative ECG definitions[d] | 3,715 / 3,755 | −0.060 (−0.090 to −0.030) | <0.001 | 1,991 / 1,949 | −0.088 (−0.129 to −0.047) | <0.001 | — | — |
| Permutation test (1,000 permutations within strata) | 3,680 / 3,728 | −0.060 | <0.001 | 1,739 / 1,669 | −0.098 | <0.001 | — | — |
| **E. Missing 2-year ECG** | | | | | | | | |
| Inverse-probability weighting for a missing 2-year ECG | 3,660 / 3,718 | −0.062 (−0.092 to −0.032) | <0.001 | 1,729 / 1,667 | −0.096 (−0.143 to −0.050) | <0.001 | −0.072 (−0.098 to −0.047) | 0.23 |
| Multiple imputation of missing 2-year scores[e] | 8,835 | −0.064 (−0.095 to −0.034) | <0.001 | 3,993 | −0.094 (−0.140 to −0.048) | <0.001 | −0.073 (−0.099 to −0.048) | 0.30 |

*continued on next page*

**Table S5.** (continued)

| | SPRINT | | | ACCORD-BP | | | Pooled | |
|---|---|---|---|---|---|---|---|---|
| **Analysis** | **n, standard / intensive** | **Difference, SD (95% CI)** | **P** | **n, standard / intensive** | **Difference, SD (95% CI)** | **P** | **Difference, SD (95% CI)** | **P het** |
| Tipping point: imputed intensive-arm values worse by 0.1 SD | 8,835 | −0.047 (−0.076 to −0.019) | 0.001 | 3,993 | −0.079 (−0.123 to −0.034) | <0.001 | — | — |
| Tipping point: imputed intensive-arm values worse by 0.2 SD | 8,835 | −0.035 (−0.065 to −0.005) | 0.023 | 3,993 | −0.066 (−0.111 to −0.020) | 0.005 | — | — |
| Tipping point: imputed intensive-arm values worse by 0.3 SD | 8,835 | −0.017 (−0.047 to 0.013) | 0.273 | 3,993 | −0.044 (−0.091 to 0.004) | 0.071 | — | — |
| Tipping point: imputed intensive-arm values worse by 0.5 SD | 8,835 | 0.017 (−0.014 to 0.048) | 0.290 | 3,993 | −0.021 (−0.068 to 0.026) | 0.387 | — | — |
| Worst-rank analysis: probability of a better result with intensive treatment[f] | 3,797 / 3,821 | 0.527 | <0.001 | 1,778 / 1,723 | 0.529 | 0.003 | — | — |
| **F. Negative control (ACCORD-BP): intensive versus standard glycemic treatment[g]** | | | | | | | | |
| ECG-Flow-HF score at 2 years | — | — | — | 1,729 / 1,679 | −0.007 (−0.053 to 0.039) | 0.77 | — | — |
| ECG-Flow-HF score at 4 years | — | — | — | 1,330 / 1,293 | −0.049 (−0.104 to 0.006) | 0.083 | — | — |

*Adjusted difference (intensive minus standard) in the change in the ECG-Flow-HF score from baseline to 2 years, in baseline-SD units; negative values favor intensive treatment. Pooled: fixed-effect inverse-variance meta-analysis; P het, Cochran Q test. — not applicable or not pooled.*

[a] *Analysis of covariance adjusted for the baseline score; in ACCORD-BP also for the randomized glycemia arm.* [b] *Clinical site in SPRINT; glycemia arm by clinical-center network in ACCORD-BP.* [c] *Cornell voltage, Sokolow-Lyon voltage and QRS duration in SPRINT; Cornell voltage and QRS duration in ACCORD-BP.* [d] *Baseline ECG defined as the earliest available ECG and the 2-year ECG as the first ECG in the 2-year window regardless of trial phase.* [e] *Missing 2-year scores of participants alive at 2 years (1,458 of 8,835 in SPRINT; 597 of 3,993 in ACCORD-BP) were imputed in 30 data sets from randomized arm, baseline score and baseline covariates; the n columns give the number analyzed; in the tipping-point rows a fixed amount was added to the imputed values of the intensive arm only.* [f] *Participants who died or developed heart failure before the 2-year ECG were ranked worst, and all others by their change in the score (Wilcoxon rank-sum test); 0.5 indicates no difference.* [g] *Difference between the randomized glycemia arms in the change in the score, adjusted for the BP arm; no effect was expected.*

*BP, blood pressure; CI, confidence interval; CKD, chronic kidney disease; CVD, cardiovascular disease; ECG, electrocardiogram; QTc, corrected QT interval; SD, standard deviation.*

**Table S6.** Effect of intensive blood-pressure lowering on the 2-year change in the ECG-Flow-HF score in subgroups (5-year output)

| | SPRINT | | ACCORD-BP | | Pooled | |
|---|---|---|---|---|---|---|
| **Subgroup** | **n** | **Difference, SD (95% CI)** | **n** | **Difference, SD (95% CI)** | **Difference, SD (95% CI)** | **P het** |
| **Age, SPRINT (P for interaction <0.001)** | | | | | | |
| < 75 years | 5,343 | −0.094 (−0.130 to −0.059) | — | — | — | — |
| ≥ 75 years | 2,065 | 0.023 (−0.031 to 0.078) | — | — | — | — |
| **Age, ACCORD-BP (P for interaction 0.93)** | | | | | | |
| < 65 years | — | — | 2,228 | −0.097 (−0.154 to −0.040) | — | — |
| ≥ 65 years | — | — | 1,180 | −0.091 (−0.169 to −0.013) | — | — |
| **Sex (P for interaction: SPRINT 0.245; ACCORD-BP 0.69)** | | | | | | |
| Men | 4,804 | −0.074 (−0.111 to −0.037) | 1,829 | −0.107 (−0.168 to −0.046) | −0.083 (−0.115 to −0.051) | 0.37 |
| Women | 2,604 | −0.042 (−0.094 to 0.010) | 1,579 | −0.090 (−0.160 to −0.021) | −0.059 (−0.101 to −0.018) | 0.27 |
| **Race (P for interaction: SPRINT 0.008; ACCORD-BP 0.94)** | | | | | | |
| Black | 2,315 | −0.123 (−0.176 to −0.070) | 736 | −0.100 (−0.203 to 0.003) | −0.118 (−0.166 to −0.071) | 0.69 |
| Non-Black | 5,093 | −0.034 (−0.070 to 0.002) | 2,672 | −0.100 (−0.151 to −0.049) | −0.056 (−0.086 to −0.026) | 0.04 |
| **Prior cardiovascular disease (P for interaction: SPRINT 0.289; ACCORD-BP 0.78)** | | | | | | |
| No prior CVD | 5,940 | −0.055 (−0.089 to −0.021) | 2,280 | −0.103 (−0.160 to −0.046) | −0.067 (−0.097 to −0.038) | 0.15 |
| Prior CVD | 1,468 | −0.092 (−0.156 to −0.028) | 1,128 | −0.090 (−0.166 to −0.013) | −0.091 (−0.140 to −0.042) | 0.96 |
| **Chronic kidney disease (P for interaction: SPRINT 0.081; ACCORD-BP 0.74)** | | | | | | |
| eGFR ≥60 mL/min/1.73 $m^2$ | 5,357 | −0.078 (−0.114 to −0.043) | 3,090 | −0.096 (−0.144 to −0.048) | −0.084 (−0.113 to −0.056) | 0.57 |
| eGFR <60 mL/min/1.73 $m^2$ | 2,051 | −0.018 (−0.075 to 0.038) | 318 | −0.127 (−0.285 to 0.032) | −0.031 (−0.084 to 0.023) | 0.21 |
| **Baseline systolic BP (third) (P for interaction: SPRINT 0.133; ACCORD-BP 0.55)** | | | | | | |
| Lowest | 2,498 | −0.103 (−0.155 to −0.051) | 1,158 | −0.132 (−0.210 to −0.055) | −0.112 (−0.156 to −0.069) | 0.55 |
| Middle | 2,565 | −0.042 (−0.093 to 0.009) | 1,172 | −0.092 (−0.172 to −0.012) | −0.057 (−0.100 to −0.014) | 0.30 |
| Highest | 2,345 | −0.035 (−0.088 to 0.019) | 1,078 | −0.072 (−0.154 to 0.009) | −0.046 (−0.091 to −0.001) | 0.45 |
| **Baseline ECG-Flow-HF score (third) (P for interaction: SPRINT 0.547; ACCORD-BP 0.015)** | | | | | | |
| Lowest | 2,517 | −0.053 (−0.107 to 0.002) | 1,148 | −0.003 (−0.088 to 0.082) | −0.038 (−0.084 to 0.008) | 0.34 |
| Middle | 2,472 | −0.049 (−0.103 to 0.004) | 1,150 | −0.152 (−0.232 to −0.072) | −0.081 (−0.125 to −0.036) | 0.04 |
| Highest | 2,419 | −0.079 (−0.126 to −0.031) | 1,110 | −0.146 (−0.218 to −0.074) | −0.099 (−0.139 to −0.060) | 0.13 |
| **Baseline calibrated 5-year risk (P for interaction: SPRINT 0.761; ACCORD-BP 0.91)** | | | | | | |
| <5% | 5,831 | −0.065 (−0.100 to −0.030) | 2,525 | −0.094 (−0.150 to −0.038) | −0.074 (−0.103 to −0.044) | 0.39 |
| 5 to <7.5% | 653 | −0.048 (−0.134 to 0.038) | 358 | −0.111 (−0.233 to 0.011) | −0.069 (−0.139 to 0.001) | 0.41 |
| ≥7.5% | 924 | −0.038 (−0.112 to 0.036) | 525 | −0.103 (−0.202 to −0.005) | −0.061 (−0.121 to −0.002) | 0.30 |
| **ECG left ventricular hypertrophy (P for interaction: SPRINT 0.434; ACCORD-BP 0.90)** | | | | | | |
| No ECG LVH | 5,907 | −0.055 (−0.089 to −0.021) | 2,860 | −0.093 (−0.144 to −0.042) | −0.067 (−0.095 to −0.038) | 0.22 |
| ECG LVH | 1,391 | −0.083 (−0.149 to −0.017) | 212 | −0.081 (−0.265 to 0.103) | −0.083 (−0.145 to −0.020) | 0.99 |

*continued on next page*

**Table S6.** (continued)

| | SPRINT | | ACCORD-BP | | Pooled | |
| --- | --- | --- | --- | --- | --- | --- |
| **Subgroup** | **n** | **Difference, SD (95% CI)** | **n** | **Difference, SD (95% CI)** | **Difference, SD (95% CI)** | **P het** |
| **Randomized glycemia arm, ACCORD-BP (P for interaction 0.18)** | | | | | | |
| Intensive glycemic treatment | — | — | 1,679 | −0.066 (−0.133 to 0.001) | — | — |
| Standard glycemic treatment | — | — | 1,729 | −0.129 (−0.192 to −0.067) | — | — |

*Adjusted difference (intensive minus standard) in the change in the ECG-Flow-HF score from baseline to 2 years within each subgroup, in baseline-SD units (analysis of covariance adjusted for the baseline score; in ACCORD-BP also for the glycemia arm). P for interaction: test of the treatment-by-subgroup interaction within each trial, not adjusted for multiple comparisons. Thirds of systolic BP and of the baseline score were defined within each trial. Pooled: fixed-effect inverse-variance meta-analysis of the subgroup-specific estimates; P het, Cochran Q test between the trials. Age was grouped differently in the two trials (75 years in SPRINT, 65 years in ACCORD-BP) and was not pooled.*

*BP, blood pressure; CI, confidence interval; CVD, cardiovascular disease; ECG, electrocardiogram; eGFR, estimated glomerular filtration rate; LVH, left ventricular hypertrophy; SD, standard deviation.*

**Table S7.** Baseline ECG-Flow-HF score and incident heart failure: 10-year output and alternative definitions of the heart-failure outcome

| | **SPRINT** | | **ACCORD-BP** | | **Pooled** | |
|---|---|---|---|---|---|---|
| **Model** | **n (HF events)** | **HR (95% CI)** | **n (HF events)** | **HR (95% CI)** | **HR (95% CI)** | **P het** |
| **A. 10-year output: baseline score and incident heart failure (primary outcome definitions)** | | | | | | |
| Unadjusted | 8,640 (131) | 3.46 (2.78–4.31) | 3,914 (122) | 3.73 (2.95–4.71) | 3.58 (3.05–4.21) | 0.65 |
| Adjusted for age and sex | 8,640 (131) | 2.76 (2.21–3.45) | 3,914 (122) | 3.64 (2.86–4.64) | 3.13 (2.66–3.69) | 0.10 |
| Main model: common covariates[a] | 8,607 (130) | 2.62 (2.08–3.30) | 3,899 (122) | 3.42 (2.66–4.38) | 2.96 (2.50–3.51) | 0.12 |
| PREVENT-HF variables, prior CVD and arm[b] | 8,548 (130) | 2.48 (1.97–3.13) | 3,897 (122) | 3.34 (2.59–4.30) | 2.84 (2.39–3.37) | 0.09 |
| Main model + Cornell voltage and ECG LVH | 8,466 (127) | 2.46 (1.93–3.13) | 3,525 (96) | 3.11 (2.34–4.13) | 2.71 (2.26–3.26) | 0.22 |
| Main model + UACR | 8,206 (127) | 2.41 (1.91–3.03) | 3,740 (117) | 3.14 (2.42–4.07) | 2.71 (2.28–3.22) | 0.14 |
| Main model + NT-proBNP and hs-troponin I[c] | 8,124 (123) | 1.68 (1.30–2.16) | — | — | — | — |
| Main model, competing risk of death (Fine–Gray)[d] | 8,607 (130) | 2.57 (2.00–3.30) | 3,899 (122) | 3.38 (2.57–4.44) | 2.91 (2.42–3.50) | 0.15 |
| Main model, no prior CVD | 6,974 (85) | 2.89 (2.18–3.81) | 2,652 (56) | 4.30 (3.04–6.08) | 3.38 (2.72–4.20) | 0.08 |
| Main model, no prior CVD and no ECG infarct pattern | 6,450 (71) | 2.94 (2.17–3.98) | 2,201 (31) | 5.26 (3.09–8.95) | 3.39 (2.61–4.41) | 0.06 |
| P for non-linearity (restricted cubic spline) | | 0.86 | | 0.55 | | |
| **B. SPRINT, alternative outcome: heart failure in the 2015 primary-publication data (5-year output)** | | | | | | |
| Unadjusted | 8,641 (124) | 3.25 (2.62–4.03) | — | — | — | — |
| Adjusted for age and sex | 8,641 (124) | 2.73 (2.19–3.39) | — | — | — | — |
| Main model: common covariates[a] | 8,608 (123) | 2.59 (2.07–3.24) | — | — | — | — |
| PREVENT-HF variables, prior CVD and arm[b] | 8,549 (123) | 2.48 (1.98–3.11) | — | — | — | — |
| Main model + Cornell voltage and ECG LVH | 8,467 (119) | 2.51 (1.98–3.18) | — | — | — | — |
| Main model + UACR | 8,207 (121) | 2.39 (1.91–2.99) | — | — | — | — |
| Main model + NT-proBNP and hs-troponin I[c] | 8,125 (116) | 1.56 (1.22–2.00) | — | — | — | — |
| Main model, competing risk of death (Fine–Gray)[d] | 8,608 (123) | 2.54 (1.97–3.27) | — | — | — | — |
| Main model, no prior CVD | 6,974 (83) | 2.89 (2.21–3.78) | — | — | — | — |
| Main model, no prior CVD and no ECG infarct pattern | 6,450 (71) | 2.92 (2.18–3.89) | — | — | — | — |
| P for non-linearity (restricted cubic spline) | | 0.61 | | | | |
| **C. SPRINT, alternative outcome: heart failure through the post-intervention close-out (5-year output)** | | | | | | |
| Unadjusted | 8,643 (170) | 3.31 (2.76–3.98) | — | — | — | — |
| Adjusted for age and sex | 8,643 (170) | 2.62 (2.17–3.15) | — | — | — | — |
| Main model: common covariates[a] | 8,610 (169) | 2.44 (2.02–2.95) | — | — | — | — |
| PREVENT-HF variables, prior CVD and arm[b] | 8,551 (169) | 2.36 (1.95–2.86) | — | — | — | — |
| Main model + Cornell voltage and ECG LVH | 8,469 (165) | 2.33 (1.91–2.84) | — | — | — | — |
| Main model + UACR | 8,209 (165) | 2.25 (1.86–2.72) | — | — | — | — |
| Main model + NT-proBNP and hs-troponin I[c] | 8,127 (160) | 1.60 (1.30–1.97) | — | — | — | — |
| Main model, competing risk of death (Fine–Gray)[d] | 8,610 (169) | 2.38 (1.94–2.93) | — | — | — | — |
| Main model, no prior CVD | 6,977 (106) | 2.61 (2.07–3.30) | — | — | — | — |
| Main model, no prior CVD and no ECG infarct pattern | 6,452 (88) | 2.61 (2.02–3.36) | — | — | — | — |
| P for non-linearity (restricted cubic spline) | | 0.98 | | | | |

*Cox regression in participants with a baseline ECG and no heart failure at baseline; HRs are per 1-SD higher baseline ECG-Flow-HF score. The corresponding results for the 5-year output*

*and the primary outcome definitions are in Table 2 of the main text. Pooled: fixed-effect inverse-variance meta-analysis on the log-HR scale; P het, Cochran Q test. — not available or not applicable (the alternative outcome data sets exist only for SPRINT).*

[a] *Age, sex, Black race, systolic BP, eGFR, prior cardiovascular disease and randomized BP arm; in ACCORD-BP also the randomized glycemia arm.* [b] *Variables of the PREVENT-HF base model, with prior cardiovascular disease and randomized arm.* [c] *SPRINT only; not measured in ACCORD-BP.* [d] *Subdistribution HR, with death without heart failure as a competing event.*

*BP, blood pressure; CI, confidence interval; CVD, cardiovascular disease; ECG, electrocardiogram; eGFR, estimated glomerular filtration rate; HF, heart failure; HR, hazard ratio; hs-troponin I, high-sensitivity troponin I; LVH, left ventricular hypertrophy; NT-proBNP, N-terminal pro-B-type natriuretic peptide; SD, standard deviation; UACR, urine albumin-to-creatinine ratio.*

**Table S8.** Calibration of ECG-Flow-HF predicted risk against observed heart failure in SPRINT and ACCORD-BP

| Trial and model output | Evaluated at, years | n (HF events by then) | Mean predicted risk, % | Observed cumulative incidence, % | Observed / expected | Calibration slope (95% CI) |
| --- | --- | --- | --- | --- | --- | --- |
| SPRINT, 5-year output | 4 | 8,643 (153) | 2.69 | 2.08 | 0.77 | 1.00 (0.85 to 1.15) |
| SPRINT, 10-year output | 4 | 8,643 (153) | 3.26 | 2.08 | 0.64 | 1.04 (0.88 to 1.19) |
| ACCORD-BP, 5-year output | 5 | 3,914 (110) | 3.83 | 3.11 | 0.81 | 1.13 (0.93 to 1.33) |
| ACCORD-BP, 10-year output | 5 | 3,914 (110) | 4.37 | 3.11 | 0.71 | 1.16 (0.96 to 1.37) |
| Pooled, 5-year output | | | | | 0.79 (0.70–0.89) | 1.05 (0.93 to 1.17) |
| Pooled, 10-year output | | | | | 0.67 (0.59–0.75) | 1.08 (0.96 to 1.21) |

*Participants with a baseline ECG and no heart failure at baseline. Predicted risk is the ECG-Flow-HF output after conversion with the recalibration formula derived in an external cohort (Supplementary Methods); no parameter was estimated in SPRINT or ACCORD-BP. Because follow-up was shorter than the model horizons, risk was evaluated at 4 years in SPRINT and 5 years in ACCORD-BP, with the predicted risk scaled to that time assuming a constant hazard within the horizon. Observed cumulative incidence: Aalen–Johansen estimator with death without heart failure as a competing event. An observed-to-expected ratio below 1 indicates that predicted risk was higher than observed risk; a calibration slope of 1 is ideal. Pooled: fixed-effect inverse-variance meta-analysis (observed-to-expected ratio pooled on the log scale); the pooled cells show the observed-to-expected ratio with its 95% CI and the pooled slope. Calibration by tenth of predicted risk is shown in Supplementary Figure S1.*

*CI, confidence interval; ECG, electrocardiogram; HF, heart failure.*

**Table S9.** Correlates of the ECG-Flow-HF score at baseline, and correlation between the change in the score and the change in each marker (5-year output)

| | **SPRINT** | | | | | **ACCORD-BP** | | | | |
|---|---|---|---|---|---|---|---|---|---|---|
| **Marker** | **n** | **$\rho$ at baseline** | **Standardized $\beta$ (95% CI)** | **n with both changes** | **$\rho$ of changes (P)** | **n** | **$\rho$ at baseline** | **Standardized $\beta$ (95% CI)** | **n with both changes** | **$\rho$ of changes (P)** |
| **Conventional ECG measures** | | | | | | | | | | |
| Cornell voltage | 9,003 | 0.13 | 0.16 (0.14 to 0.18) | 7,408 | 0.02 (P=0.045) | 4,060 | 0.11 | 0.12 (0.09 to 0.15) | 3,406 | 0.05 (P=0.004) |
| Cornell product | 9,003 | 0.20 | 0.24 (0.21 to 0.26) | 7,408 | 0.03 (P=0.007) | 4,060 | 0.17 | 0.19 (0.16 to 0.22) | 3,406 | 0.04 (P=0.019) |
| Sokolow-Lyon voltage | 8,854 | 0.01 | 0.02 (−0.01 to 0.04) | 7,167 | 0.01 (P=0.54) | — | — | — | — | — |
| QRS duration | 9,003 | 0.21 | 0.26 (0.24 to 0.28) | 7,408 | 0.02 (P=0.18) | 4,062 | 0.21 | 0.22 (0.19 to 0.26) | 3,408 | −0.02 (P=0.22) |
| Heart rate | 9,003 | 0.12 | 0.22 (0.20 to 0.24) | 7,408 | 0.23 (P<0.001) | 4,062 | 0.15 | 0.23 (0.20 to 0.26) | 3,408 | 0.20 (P<0.001) |
| PR interval | 8,847 | 0.14 | 0.13 (0.11 to 0.16) | 7,175 | −0.04 (P<0.001) | 4,014 | 0.14 | 0.13 (0.10 to 0.16) | 3,347 | 0.02 (P=0.33) |
| QTc interval | 9,003 | 0.35 | 0.41 (0.39 to 0.43) | 7,408 | 0.23 (P<0.001) | 4,062 | 0.26 | 0.30 (0.27 to 0.34) | 3,408 | 0.13 (P<0.001) |
| **Blood pressure, clinical risk scores and treatment** | | | | | | | | | | |
| Systolic BP | 9,003 | 0.11 | 0.12 (0.10 to 0.15) | 7,405 | 0.12 (P<0.001) | 4,062 | 0.11 | 0.11 (0.08 to 0.14) | 3,404 | 0.07 (P<0.001) |
| Number of BP drug classes | 9,003 | 0.18 | 0.14 (0.12 to 0.16) | 7,403 | −0.08 (P<0.001) | 4,062 | 0.19 | 0.14 (0.11 to 0.17) | 3,407 | −0.05 (P=0.008) |
| PREVENT-HF 10-year risk | 8,943 | 0.34 | 0.10 (0.10 to 0.11) | 7,267 | 0.06 (P<0.001) | 4,060 | 0.31 | 0.16 (0.14 to 0.18) | 3,355 | 0.05 (P=0.002) |
| WATCH-DM score | — | — | — | — | — | 4,059 | 0.38 | 0.22 (0.20 to 0.24) | 3,353 | 0.07 (P<0.001) |
| **Laboratory markers** | | | | | | | | | | |
| NT-proBNP (log)[a] | 8,494 | 0.42 | 0.32 (0.30 to 0.33) | 6,824 | 0.07 (P<0.001) | — | — | — | — | — |
| hs-troponin I (log)[a] | 8,506 | 0.39 | 0.31 (0.29 to 0.33) | 6,843 | 0.10 (P<0.001) | — | — | — | — | — |
| eGFR | 9,003 | −0.16 | −0.06 (−0.08 to −0.04) | 7,313 | 0.05 (P<0.001) | 4,062 | −0.11 | −0.03 (−0.06 to −0.00) | 3,357 | 0.01 (P=0.65) |
| UACR (log) | 8,594 | 0.24 | 0.17 (0.15 to 0.19) | 6,626 | 0.13 (P<0.001) | 3,900 | 0.24 | 0.19 (0.16 to 0.22) | 3,050 | 0.08 (P<0.001) |
| Serum potassium | 9,003 | 0.00 | −0.03 (−0.05 to −0.01) | 7,337 | −0.05 (P<0.001) | 4,058 | 0.03 | 0.00 (−0.03 to 0.03) | 3,361 | −0.01 (P=0.52) |
| **Cardiac MRI (SPRINT-HEART substudy)** | | | | | | | | | | |
| Cardiac MRI: LV mass index[b] | 335 | 0.24 | 0.29 (0.18 to 0.41) | 271 | 0.06 (P=0.34) | — | — | — | — | — |
| Cardiac MRI: LV mass-to-volume ratio[b] | 335 | 0.21 | 0.24 (0.14 to 0.35) | 270 | 0.07 (P=0.24) | — | — | — | — | — |
| Cardiac MRI: LV ejection fraction[b] | 335 | 0.02 | −0.02 (−0.14 to 0.09) | 270 | −0.01 (P=0.85) | — | — | — | — | — |
| Cardiac MRI: native T1[b] | 273 | 0.22 | 0.25 (0.13 to 0.37) | 204 | 0.07 (P=0.32) | — | — | — | — | — |

*$\rho$ at baseline: Spearman correlation between the baseline ECG-Flow-HF score and the baseline value of the marker. Standardized $\beta$: difference in the marker (in SDs of the marker) per 1-SD higher ECG-Flow-HF score, adjusted for age, sex, Black race, systolic BP, eGFR and prior cardiovascular disease (omitting the marker itself where it is one of these covariates). $\rho$ of changes: Spearman correlation between the change in the ECG-Flow-HF score and the change in the marker from baseline to follow-up (2 years unless stated). — not measured in that trial.*

[a] *SPRINT only; change from baseline to 12 months.* [b] *SPRINT-HEART cardiac magnetic resonance substudy; change from baseline to 18 months.*

*BP, blood pressure; CI, confidence interval; ECG, electrocardiogram; eGFR, estimated glomerular filtration rate; hs-troponin I, high-sensitivity troponin I; LV, left ventricular; MRI, magnetic resonance imaging; NT-proBNP, N-terminal pro-B-type natriuretic peptide; QTc, corrected QT interval; SD, standard deviation; UACR, urine albumin-to-creatinine ratio.*

**Table S10.** Nested models at the landmark: prognostic information in the baseline ECG-Flow-HF score, the follow-up score, and both

| | | C statistic (95% CI) | | | | Model with both scores: HR per 1 SD (95% CI) | | Likelihood-ratio P | |
|---|---|---|---|---|---|---|---|---|---|
| **Trial** | **n (HF events)** | **Covariates + baseline score** | **Covariates + follow-up score** | **Covariates + both scores** | **Gain from adding the follow-up score** | **Follow-up score** | **Baseline score** | **Follow-up adds to baseline** | **Baseline adds to follow-up** |
| **5-year output (main analysis); landmark at the 2-year ECG** | | | | | | | | | |
| SPRINT | 7,057 (50) | 0.785 (0.706 to 0.845) | 0.837 (0.779 to 0.885) | 0.837 (0.781 to 0.886) | 0.052 (0.006 to 0.103) | 3.02 (1.86–4.90) | 0.86 (0.56–1.32) | <0.001 | 0.49 |
| ACCORD-BP | 3,239 (78) | 0.786 (0.730 to 0.833) | 0.810 (0.762 to 0.852) | 0.813 (0.760 to 0.856) | 0.027 (0.010 to 0.044) | 2.12 (1.42–3.16) | 1.67 (1.12–2.50) | <0.001 | 0.010 |
| Pooled gain in C (fixed effect) | | | | | 0.030 (0.014 to 0.046) | | | P het 0.34 | |
| **10-year output; landmark at the 2-year ECG** | | | | | | | | | |
| SPRINT | 7,057 (50) | 0.786 (0.706 to 0.848) | 0.828 (0.763 to 0.881) | 0.828 (0.763 to 0.880) | 0.042 (0.001 to 0.087) | 2.92 (1.74–4.89) | 0.90 (0.57–1.42) | <0.001 | 0.66 |
| ACCORD-BP | 3,239 (78) | 0.787 (0.737 to 0.833) | 0.808 (0.761 to 0.850) | 0.813 (0.764 to 0.856) | 0.026 (0.009 to 0.042) | 2.21 (1.45–3.37) | 1.68 (1.11–2.55) | <0.001 | 0.011 |
| Pooled gain in C (fixed effect) | | | | | 0.028 (0.013 to 0.044) | | | P het 0.49 | |
| **5-year output; landmark at the 4-year ECG** | | | | | | | | | |
| ACCORD-BP[a] | 2,461 (20) | 0.707 (0.540 to 0.832) | 0.753 (0.589 to 0.866) | 0.753 (0.588 to 0.866) | 0.046 (0.011 to 0.079) | 2.79 (1.28–6.10) | 1.19 (0.60–2.36) | 0.007 | 0.62 |
| **5-year output; SPRINT, alternative heart-failure outcomes; landmark at the 2-year ECG** | | | | | | | | | |
| Heart failure in the 2015 primary-publication data | 7,068 (47) | 0.753 (0.678 to 0.819) | 0.813 (0.759 to 0.865) | 0.814 (0.758 to 0.864) | 0.061 (0.011 to 0.112) | 3.20 (1.96–5.23) | 0.79 (0.52–1.22) | <0.001 | 0.30 |
| Heart failure through the post-intervention close-out | 7,077 (85) | 0.816 (0.763 to 0.863) | 0.848 (0.807 to 0.883) | 0.845 (0.802 to 0.880) | 0.029 (0.007 to 0.051) | 2.41 (1.65–3.53) | 1.10 (0.77–1.56) | <0.001 | 0.60 |

*Participants with a baseline and a follow-up ECG who were alive and free of heart failure at the follow-up ECG (the landmark); follow-up for heart failure starts at the landmark. Covariates: age, sex, Black race, systolic BP, eGFR, prior cardiovascular disease and randomized arm (in ACCORD-BP also the glycemia arm). C statistics: Harrell's C of Cox models whose linear predictor was obtained by 5-fold cross-fitting; 95% CIs from 500 bootstrap resamples. The gain is the difference between the model with both scores and the model with the baseline score only. HRs are per 1 baseline SD of each score in the model containing both scores. Pooled: fixed-effect inverse-variance meta-analysis; P het, Cochran Q test.*

[a] *SPRINT had too few heart-failure events after the 4-year ECG for this analysis.*

*BP, blood pressure; CI, confidence interval; ECG, electrocardiogram; eGFR, estimated glomerular filtration rate; HF, heart failure; HR, hazard ratio; SD, standard deviation.*

**Table S11.** Change in ECG-Flow-HF on the absolute-risk scale and subsequent heart failure: hazard ratios, per-unit statements and calibration of change

| Measure | SPRINT, estimate (95% CI) | ACCORD-BP, estimate (95% CI) | Pooled, estimate (95% CI) | P het |
| --- | --- | --- | --- | --- |
| **5-year output (main analysis): SPRINT 7,057 (50); ACCORD-BP 3,239 (78) participants (HF events)** | | | | |
| HR per doubling of calibrated risk (2-year ÷ baseline)[a] | 1.95 (1.46–2.61) | 1.63 (1.26–2.10) | 1.76 (1.45–2.13) | 0.36 |
| HR per 1-percentage-point higher calibrated risk[a] | 1.11 (1.05–1.16) | 1.05 (1.01–1.09) | 1.07 (1.04–1.10) | 0.12 |
| Lower HF risk per 1-percentage-point lower calibrated risk, %[b] | 9.5 (5.0 to 13.9) | 4.9 (1.1 to 8.5) | 6.7 (3.8 to 9.5) | 0.12 |
| Lower HF risk per 10% relative reduction in calibrated hazard, %[b] | 9.3 (5.3 to 13.0) | 6.8 (3.2 to 10.2) | 7.9 (5.3 to 10.4) | 0.35 |
| Lower HF risk per 50% relative reduction in calibrated hazard, %[b] | 47.2 (30.2 to 60.1) | 37.0 (19.5 to 50.7) | 41.7 (29.9 to 51.5) | 0.35 |
| Lower HF risk per 0.5-SD lower score, %[b] | 42.5 (26.8 to 54.8) | 31.4 (16.2 to 43.8) | 36.1 (25.5 to 45.2) | 0.27 |
| Calibration-of-change slope, no other covariates[c] | 1.10 (0.71 to 1.50) | 0.74 (0.39 to 1.09) | 0.90 (0.63 to 1.16) | 0.18 |
| Calibration-of-change slope, adjusted for the main-model covariates[c] | 0.92 (0.52 to 1.32) | 0.67 (0.31 to 1.02) | — | — |
| P for a calibration-of-change slope different from 1 | 0.61 | 0.14 | | |
| **10-year output: SPRINT 7,057 (50); ACCORD-BP 3,239 (78) participants (HF events)** | | | | |
| HR per doubling of calibrated risk (2-year ÷ baseline)[a] | 1.97 (1.42–2.74) | 1.71 (1.29–2.27) | 1.82 (1.47–2.25) | 0.52 |
| HR per 1-percentage-point higher calibrated risk[a] | 1.06 (1.03–1.08) | 1.04 (1.02–1.07) | 1.05 (1.03–1.07) | 0.49 |
| Lower HF risk per 1-percentage-point lower calibrated risk, %[b] | 5.2 (2.6 to 7.8) | 4.0 (1.7 to 6.2) | 4.5 (2.8 to 6.2) | 0.49 |
| Lower HF risk per 10% relative reduction in calibrated hazard, %[b] | 8.9 (4.7 to 13.0) | 7.1 (3.4 to 10.7) | 7.9 (5.1 to 10.6) | 0.52 |
| Lower HF risk per 50% relative reduction in calibrated hazard, %[b] | 46.0 (27.3 to 59.9) | 38.5 (20.4 to 52.5) | 41.8 (29.3 to 52.1) | 0.52 |
| Lower HF risk per 0.5-SD lower score, %[b] | 41.5 (24.2 to 54.8) | 32.8 (17.0 to 45.5) | 36.4 (25.1 to 46.0) | 0.42 |
| Calibration-of-change slope, no other covariates[c] | 1.06 (0.63 to 1.48) | 0.77 (0.40 to 1.14) | 0.89 (0.62 to 1.17) | 0.32 |
| Calibration-of-change slope, adjusted for the main-model covariates[c] | 0.89 (0.46 to 1.32) | 0.70 (0.33 to 1.07) | — | — |
| P for a calibration-of-change slope different from 1 | 0.80 | 0.22 | | |

*Landmark analysis at the 2-year ECG in participants alive and free of heart failure at that time. All estimates relate the change between baseline and 2 years to heart failure after the landmark and are observational: they describe an association, not the effect of lowering the score. Pooled: fixed-effect inverse-variance meta-analysis; P het, Cochran Q test.*

[a] *Cox models adjusted for the baseline calibrated risk and the main-model covariates (age, sex, Black race, systolic BP, eGFR, prior cardiovascular disease, randomized arm; in ACCORD-BP also the glycemia arm).* [b] *Derived from the same adjusted models as* $100 \times (1 - HR)$ *for the stated reduction; for example, a 50% relative reduction corresponds to halving of the calibrated hazard.* [c] *Coefficient of the change in the calibrated log-hazard in a Cox model that also contains the baseline calibrated log-hazard. A slope of 1 means that a given change in predicted hazard was matched by the same change in observed hazard, so that changes can be read at face value; a slope below 1 means that observed risk changed less than predicted.*

*BP, blood pressure; CI, confidence interval; ECG, electrocardiogram; eGFR, estimated glomerular filtration rate; HF, heart failure; HR, hazard ratio; SD, standard deviation.*

**Table S12.** Reclassification of heart-failure risk at the 2-year landmark: categorical net reclassification improvement

| Trial | n (HF events) | Evaluated at, years after the landmark | Moved up / down / unchanged, % | Event NRI (95% CI) | Non-event NRI (95% CI) | Overall NRI (95% CI) |
|---|---|---|---|---|---|---|
| **A. Updated 2-year risk versus baseline risk, ECG-Flow-HF 5-year output (main analysis)** | | | | | | |
| SPRINT | 7,085 (50) | 1.8 | 13.1 / 9.1 / 77.8 | 0.508 (0.273 to 0.675) | −0.036 (−0.047 to −0.025) | 0.472 (0.235 to 0.637) |
| ACCORD-BP | 3,249 (78) | 3.0 | 14.4 / 10.6 / 75.0 | 0.153 (−0.027 to 0.305) | −0.035 (−0.052 to −0.018) | 0.118 (−0.065 to 0.269) |
| Pooled (fixed effect) | | | | | | 0.262 (0.133 to 0.390); P het 0.008 |
| **B. Updated 2-year risk versus baseline risk, ECG-Flow-HF 10-year output** | | | | | | |
| SPRINT | 7,085 (50) | 1.8 | 20.9 / 15.0 / 64.1 | 0.262 (0.109 to 0.464) | −0.057 (−0.071 to −0.042) | 0.205 (0.051 to 0.406) |
| ACCORD-BP | 3,249 (78) | 3.0 | 23.2 / 17.6 / 59.1 | 0.093 (−0.031 to 0.204) | −0.055 (−0.077 to −0.034) | 0.037 (−0.084 to 0.150) |
| Pooled (fixed effect) | | | | | | 0.095 (−0.004 to 0.193); P het 0.12 |
| **C. Updated ECG-Flow-HF versus updated PREVENT-HF (both 10-year heart-failure risk at the 2-year visit)** | | | | | | |
| SPRINT | 6,975 (49) | 1.8 | 12.3 / 50.5 / 37.3 | 0.093 (−0.094 to 0.277) | 0.386 (0.368 to 0.402) | 0.478 (0.290 to 0.661) |
| ACCORD-BP | 3,208 (76) | 3.0 | 7.3 / 61.6 / 31.0 | −0.027 (−0.188 to 0.112) | 0.555 (0.531 to 0.577) | 0.527 (0.356 to 0.666) |
| Pooled (fixed effect) | | | | | | 0.510 (0.388 to 0.632); P het 0.71 |

*Participants alive and free of heart failure at the 2-year ECG. Risk categories: <5%, 5 to <7.5%, 7.5 to <10% and ≥10% calibrated risk at the horizon of each output. Moved up / down: percentage of participants whose category was higher / lower with the updated risk than with the comparator. The net reclassification improvement (NRI) was calculated from Kaplan–Meier event probabilities at 3 years after the landmark or, when follow-up was shorter, at the 80th percentile of follow-up; the event NRI is the net proportion of participants with heart failure moved to a higher category and the non-event NRI the net proportion without heart failure moved to a lower category. 95% CIs from 500 bootstrap resamples. In panel C most of the overall NRI came from participants without events, because PREVENT-HF placed most participants in higher categories than ECG-Flow-HF. Pooled: fixed-effect inverse-variance meta-analysis; P het, Cochran Q test.*

*CI, confidence interval; ECG, electrocardiogram; HF, heart failure; NRI, net reclassification improvement.*

**Table S13.** Change in ECG-Flow-HF risk category between baseline and 2 years and subsequent heart failure, for the 5-year and 10-year outputs

| | SPRINT | | | ACCORD-BP | | | Pooled | |
|---|---|---|---|---|---|---|---|---|
| **Group** | **n (HF events)** | **Rate per 1,000 person-years** | **HR (95% CI)** | **n (HF events)** | **Rate per 1,000 person-years** | **HR (95% CI)** | **HR (95% CI)** | **P het** |
| **A. Transition groups, 10-year output (as in Figure 3 of the main text)** | | | | | | | | |
| Low at baseline and at 2 years (<5%) | 2,917 (3) | 0.8 | 1 (reference) | 1,100 (5) | 1.5 | 1 (reference) | — | — |
| Low at baseline, higher category at 2 years | 895 (7) | 6.1 | 6.06 (1.56–23.60) | 437 (9) | 6.9 | 4.53 (1.52–13.53) | 5.08 (2.17–11.90) | 0.74 |
| Not low at baseline (≥5%), lower category at 2 years | 1,060 (3) | 2.2 | 2.38 (0.48–11.84) | 572 (6) | 3.5 | 1.98 (0.60–6.53) | 2.11 (0.81–5.51) | 0.86 |
| Not low at baseline (≥5%), same or higher category at 2 years | 2,185 (37) | 13.7 | 10.02 (3.01–33.38) | 1,130 (58) | 18.0 | 9.12 (3.60–23.13) | 9.45 (4.53–19.72) | 0.90 |
| **B. Transition groups, 5-year output** | | | | | | | | |
| Low at baseline and at 2 years (<5%) | 5,045 (12) | 1.8 | 1 (reference) | 2,141 (18) | 2.8 | 1 (reference) | — | — |
| Low at baseline, higher category at 2 years | 619 (14) | 18.4 | 7.16 (3.25–15.78) | 312 (8) | 8.6 | 2.77 (1.20–6.42) | 4.58 (2.58–8.14) | 0.11 |
| Not low at baseline (≥5%), lower category at 2 years | 643 (6) | 7.5 | 3.06 (1.13–8.26) | 343 (13) | 12.7 | 3.96 (1.92–8.15) | 3.62 (2.02–6.50) | 0.68 |
| Not low at baseline (≥5%), same or higher category at 2 years | 750 (18) | 19.8 | 6.06 (2.81–13.06) | 443 (39) | 31.7 | 8.85 (4.94–15.86) | 7.71 (4.84–12.26) | 0.44 |
| **C. Change in risk category, 5-year output** | | | | | | | | |
| Moved to a lower category | 646 (6) | 7.5 | 1.11 (0.41–3.03) | 344 (13) | 12.7 | 0.77 (0.41–1.46) | 0.86 (0.50–1.47) | 0.55 |
| Same category | 5,512 (19) | 2.7 | 1 (reference) | 2,438 (40) | 5.5 | 1 (reference) | 1 (reference) | |
| Moved to a higher category | 927 (25) | 21.8 | 4.20 (2.25–7.84) | 467 (25) | 18.3 | 2.08 (1.26–3.44) | 2.74 (1.85–4.06) | 0.08 |
| **D. Change in risk category, 10-year output** | | | | | | | | |
| Moved to a lower category | 1,065 (3) | 2.2 | 0.41 (0.12–1.36) | 573 (6) | 3.5 | 0.30 (0.13–0.70) | 0.33 (0.17–0.67) | 0.69 |
| Same category | 4,538 (30) | 5.1 | 1 (reference) | 1,921 (58) | 10.2 | 1 (reference) | 1 (reference) | |
| Moved to a higher category | 1,482 (17) | 9.1 | 2.47 (1.25–4.90) | 755 (14) | 6.3 | 1.28 (0.66–2.49) | 1.76 (1.09–2.84) | 0.18 |
| **E. Alternative definition: change of more than 0.5 baseline SD, 5-year output** | | | | | | | | |
| Decrease of more than 0.5 SD | 1,356 (4) | 2.3 | 0.48 (0.16–1.41) | 679 (12) | 6.0 | 0.65 (0.34–1.25) | 0.60 (0.35–1.05) | 0.63 |
| Within ±0.5 SD | 3,873 (23) | 4.7 | 1 (reference) | 1,713 (43) | 8.5 | 1 (reference) | 1 (reference) | |
| Increase of more than 0.5 SD | 1,856 (23) | 9.6 | 3.63 (1.95–6.76) | 857 (23) | 8.9 | 2.44 (1.42–4.18) | 2.89 (1.92–4.35) | 0.34 |

*Landmark analysis at the 2-year ECG in participants alive and free of heart failure at that time. Risk categories: low (<5%), borderline (5 to <7.5%), intermediate (7.5 to <10%) and high (≥10%) calibrated risk at the horizon of the output. Panels A and B: HRs versus participants who stayed in the low category, adjusted for age, sex, Black race, systolic BP, eGFR, prior cardiovascular disease and randomized arm (in ACCORD-BP also the glycemia arm). Panels C to E: HRs versus the stable group, adjusted for the same covariates and the baseline score. Pooled: fixed-effect inverse-variance meta-analysis on the log-HR scale; P het, Cochran Q test. Confidence intervals are wide where few events occurred. In panels A and B, group sizes and rates refer to participants with complete covariate data, who were included in the adjusted models (7,057 in SPRINT and 3,239 in ACCORD-BP); panels C to E and Figure 3 of the main text show all participants at the landmark (7,085 and 3,249).*

*BP, blood pressure; CI, confidence interval; ECG, electrocardiogram; eGFR, estimated glomerular filtration rate; HF, heart failure; HR, hazard ratio; SD, standard deviation.*

**Table S14.** Response of ECG-Flow-HF and comparator markers to intensive blood-pressure lowering

| | **SPRINT** | | | **ACCORD-BP** | | | **Pooled** | |
|---|---|---|---|---|---|---|---|---|
| **Marker** | **n** | **Treatment effect, SD (95% CI)** | **SRM (95% CI)** | **n** | **Treatment effect, SD (95% CI)** | **SRM (95% CI)** | **Treatment effect, SD (95% CI)** | **P het** |
| **AI-ECG** | | | | | | | | |
| ECG-Flow-HF, 5-year output | 7,408 | −0.060 (−0.090 to −0.030) | −0.086 (−0.129 to −0.043) | 3,408 | −0.098 (−0.144 to −0.052) | −0.140 (−0.205 to −0.074) | −0.072 (−0.097 to −0.046) | 0.18 |
| ECG-Flow-HF, 10-year output | 7,408 | −0.038 (−0.067 to −0.008) | −0.055 (−0.098 to −0.012) | 3,408 | −0.078 (−0.124 to −0.033) | −0.113 (−0.179 to −0.047) | −0.050 (−0.074 to −0.025) | 0.14 |
| **Conventional ECG measures** | | | | | | | | |
| Cornell voltage | 7,408 | −0.191 (−0.220 to −0.162) | −0.282 (−0.325 to −0.239) | 3,406 | −0.158 (−0.198 to −0.119) | −0.248 (−0.310 to −0.187) | −0.180 (−0.203 to −0.156) | 0.19 |
| Cornell product | 7,408 | −0.144 (−0.173 to −0.116) | −0.224 (−0.268 to −0.180) | 3,406 | −0.124 (−0.161 to −0.087) | −0.201 (−0.262 to −0.141) | −0.137 (−0.160 to −0.115) | 0.40 |
| Sokolow-Lyon voltage | 7,167 | −0.145 (−0.169 to −0.121) | −0.258 (−0.302 to −0.215) | — | — | — | — | — |
| QRS duration | 7,408 | 0.004 (−0.020 to 0.028) | 0.008 (−0.037 to 0.053) | 3,408 | 0.027 (−0.008 to 0.062) | 0.050 (−0.015 to 0.115) | 0.012 (−0.008 to 0.031) | 0.30 |
| Heart rate | 7,408 | −0.126 (−0.163 to −0.089) | −0.138 (−0.178 to −0.097) | 3,408 | −0.228 (−0.283 to −0.173) | −0.251 (−0.312 to −0.190) | −0.158 (−0.188 to −0.127) | 0.002 |
| PR interval | 7,175 | 0.069 (0.043 to 0.096) | 0.121 (0.076 to 0.167) | 3,347 | 0.101 (0.059 to 0.142) | 0.164 (0.095 to 0.232) | 0.078 (0.056 to 0.100) | 0.22 |
| QTc interval | 7,408 | −0.093 (−0.130 to −0.056) | −0.111 (−0.154 to −0.067) | 3,408 | −0.087 (−0.145 to −0.030) | −0.088 (−0.146 to −0.030) | −0.091 (−0.122 to −0.060) | 0.87 |
| **Blood pressure, clinical risk scores and treatment** | | | | | | | | |
| Systolic BP | 8,143 | −0.972 (−1.000 to −0.945) | −0.929 (−0.962 to −0.896) | 3,803 | −0.912 (−0.954 to −0.871) | −0.915 (−0.966 to −0.864) | −0.954 (−0.977 to −0.931) | 0.02 |
| Number of BP drug classes | 8,139 | 0.954 (0.916 to 0.991) | 1.019 (0.973 to 1.065) | 3,923 | 1.036 (0.965 to 1.107) | 0.943 (0.872 to 1.014) | 0.972 (0.938 to 1.005) | 0.04 |
| PREVENT-HF 10-year risk | 7,773 | −0.040 (−0.051 to −0.028) | −0.163 (−0.212 to −0.114) | 3,673 | −0.072 (−0.110 to −0.033) | −0.127 (−0.194 to −0.059) | −0.042 (−0.054 to −0.031) | 0.12 |
| WATCH-DM score | — | — | — | 3,353 | 0.154 (0.110 to 0.198) | 0.239 (0.170 to 0.308) | — | — |
| **Laboratory markers** | | | | | | | | |
| NT-proBNP (log)[a] | 7,731 | −0.083 (−0.111 to −0.056) | −0.132 (−0.175 to −0.088) | — | — | — | — | — |
| hs-troponin I (log)[a] | 7,750 | −0.076 (−0.101 to −0.051) | −0.141 (−0.188 to −0.095) | — | — | — | — | — |
| eGFR | 7,827 | −0.206 (−0.230 to −0.183) | −0.414 (−0.462 to −0.366) | 3,678 | −0.336 (−0.386 to −0.285) | −0.441 (−0.508 to −0.373) | −0.229 (−0.250 to −0.208) | <0.001 |
| UACR (log) | 7,086 | −0.228 (−0.261 to −0.195) | −0.313 (−0.359 to −0.266) | 3,343 | −0.190 (−0.237 to −0.144) | −0.257 (−0.320 to −0.194) | −0.215 (−0.242 to −0.188) | 0.20 |
| Serum potassium | 7,852 | −0.099 (−0.141 to −0.057) | −0.097 (−0.137 to −0.056) | 3,691 | 0.025 (−0.025 to 0.076) | 0.022 (−0.022 to 0.065) | −0.049 (−0.081 to −0.017) | <0.001 |

*continued on next page*

**Table S14.** (continued)

| | SPRINT | | | ACCORD-BP | | | Pooled | |
|---|---|---|---|---|---|---|---|---|
| **Marker** | **n** | **Treatment effect, SD (95% CI)** | **SRM (95% CI)** | **n** | **Treatment effect, SD (95% CI)** | **SRM (95% CI)** | **Treatment effect, SD (95% CI)** | **P het** |
| **Cardiac MRI (SPRINT-HEART substudy)** | | | | | | | | |
| Cardiac MRI: LV mass index[b] | 298 | −0.041 (−0.123 to 0.040) | −0.098 (−0.290 to 0.095) | — | — | — | — | — |
| Cardiac MRI: LV mass-to-volume ratio[b] | 297 | −0.192 (−0.307 to −0.078) | −0.350 (−0.563 to −0.138) | — | — | — | — | — |
| Cardiac MRI: LV ejection fraction[b] | 297 | 0.011 (−0.102 to 0.124) | 0.020 (−0.188 to 0.227) | — | — | — | — | — |
| Cardiac MRI: native T1[b] | 230 | −0.011 (−0.233 to 0.211) | −0.012 (−0.245 to 0.221) | — | — | — | — | — |

*Treatment effect: adjusted difference (intensive minus standard) in the change of each marker from baseline to follow-up, in units of the baseline SD of that marker (analysis of covariance adjusted for the baseline value; in ACCORD-BP also for the glycemia arm). Follow-up was at 2 years, except 12 months for the blood biomarkers and 18 months for cardiac MRI. Markers are shown in their natural direction, so a negative value means a lower value with intensive treatment. SRM, standardized response mean: the treatment effect divided by the SD of the change in the standard-treatment arm; it expresses the treatment signal relative to the natural variability of the change. Pooled: fixed-effect inverse-variance meta-analysis of the treatment effect; P het, Cochran Q test. Pooled SRMs are shown in Figure 4 of the main text. — not measured in that trial.*

[a] *SPRINT only; 12 months.* [b] *SPRINT-HEART cardiac magnetic resonance substudy; 18 months.*

*AI, artificial intelligence; BP, blood pressure; CI, confidence interval; ECG, electrocardiogram; eGFR, estimated glomerular filtration rate; hs-troponin I, high-sensitivity troponin I; LV, left ventricular; MRI, magnetic resonance imaging; NT-proBNP, N-terminal pro-B-type natriuretic peptide; QTc, corrected QT interval; SD, standard deviation; SRM, standardized response mean; UACR, urine albumin-to-creatinine ratio.*

**Table S15.** Change in ECG-Flow-HF and in comparator markers and subsequent heart failure, by trial

| | SPRINT | | | ACCORD-BP | | | Pooled | | |
|---|---|---|---|---|---|---|---|---|---|
| **Marker** | **n (HF events)** | **HR per 1-SD change in the marker (95% CI)** | **HR per 1-SD change in ECG-Flow-HF, adjusted for the marker (95% CI)** | **n (HF events)** | **HR per 1-SD change in the marker (95% CI)** | **HR per 1-SD change in ECG-Flow-HF, adjusted for the marker (95% CI)** | **HR per 1-SD change in the marker (95% CI)** | **HR per 1-SD change in ECG-Flow-HF, adjusted for the marker (95% CI)** | **P het** |
| **AI-ECG** | | | | | | | | | |
| ECG-Flow-HF, 5-year output | 7,057 (50) | 2.17 (1.55–3.05) | Reference | 3,239 (78) | 1.74 (1.30–2.33) | Reference | 1.91 (1.53–2.39) | Reference | 0.33 |
| ECG-Flow-HF, 10-year output | 7,057 (50) | 2.08 (1.46–2.96) | Reference | 3,239 (78) | 1.78 (1.31–2.41) | Reference | 1.90 (1.51–2.39) | Reference | 0.51 |
| **Conventional ECG measures** | | | | | | | | | |
| Cornell voltage | 7,057 (50) | 1.19 (0.92–1.53) | 2.14 (1.52–3.00) | 3,237 (78) | 1.07 (0.86–1.33) | 1.76 (1.31–2.37) | 1.11 (0.94–1.32) | 1.92 (1.53–2.39) | 0.54 |
| Cornell product | 7,057 (50) | 1.11 (0.90–1.38) | 2.17 (1.53–3.06) | 3,237 (78) | 1.08 (0.90–1.29) | 1.74 (1.30–2.34) | 1.09 (0.95–1.25) | 1.91 (1.53–2.39) | 0.83 |
| Sokolow-Lyon voltage | 6,829 (49) | 1.51 (1.16–1.96) | 2.49 (1.75–3.56) | — | — | — | — | — | — |
| QRS duration | 7,057 (50) | 1.20 (1.01–1.42) | 2.16 (1.53–3.06) | 3,239 (78) | 1.07 (0.91–1.26) | 1.75 (1.30–2.35) | 1.13 (1.01–1.27) | 1.91 (1.53–2.40) | 0.36 |
| Heart rate | 7,057 (50) | 1.28 (0.97–1.69) | 2.13 (1.50–3.01) | 3,239 (78) | 1.28 (1.00–1.64) | 1.70 (1.26–2.29) | 1.28 (1.07–1.54) | 1.87 (1.49–2.34) | 0.98 |
| PR interval | 6,870 (46) | 1.04 (0.81–1.32) | 2.30 (1.58–3.34) | 3,194 (72) | 1.13 (0.95–1.35) | 1.79 (1.32–2.43) | 1.10 (0.95–1.26) | 1.98 (1.56–2.51) | 0.56 |
| QTc interval | 7,057 (50) | 1.33 (1.04–1.70) | 2.10 (1.47–3.01) | 3,239 (78) | 1.14 (0.93–1.40) | 1.75 (1.30–2.36) | 1.21 (1.04–1.42) | 1.89 (1.50–2.38) | 0.34 |
| **Blood pressure, clinical risk scores and treatment** | | | | | | | | | |
| Systolic BP | 7,054 (50) | 1.09 (0.66–1.81) | 2.17 (1.55–3.05) | 3,235 (78) | 1.42 (0.98–2.07) | 1.73 (1.29–2.31) | 1.30 (0.96–1.75) | 1.90 (1.53–2.38) | 0.41 |
| Number of BP drug classes | 7,052 (50) | 1.20 (0.84–1.72) | 2.15 (1.52–3.04) | 3,238 (78) | 1.02 (0.78–1.34) | 1.68 (1.25–2.25) | 1.08 (0.87–1.35) | 1.86 (1.49–2.33) | 0.48 |
| PREVENT-HF 10-year risk | 6,950 (49) | 1.16 (0.87–1.54) | 2.31 (1.63–3.27) | 3,198 (76) | 1.13 (0.91–1.41) | 1.70 (1.26–2.29) | 1.14 (0.96–1.36) | 1.94 (1.55–2.43) | 0.90 |
| WATCH-DM score | — | — | — | 3,196 (76) | 1.16 (0.93–1.45) | 1.68 (1.24–2.26) | — | — | — |
| **Laboratory markers** | | | | | | | | | |
| NT-proBNP (log)[a] | 6,522 (48) | 1.70 (1.29–2.24) | 1.74 (1.23–2.47) | — | — | — | — | — | — |
| hs-troponin I (log)[a] | 6,541 (48) | 1.50 (1.24–1.82) | 1.96 (1.38–2.78) | — | — | — | — | — | — |
| eGFR | 6,996 (49) | 0.80 (0.59–1.09) | 2.33 (1.65–3.28) | 3,200 (76) | 0.85 (0.67–1.08) | 1.71 (1.27–2.30) | 0.83 (0.68–1.00) | 1.95 (1.56–2.44) | 0.77 |
| UACR (log) | 6,309 (46) | 1.44 (1.10–1.87) | 2.06 (1.44–2.95) | 2,896 (72) | 1.28 (1.03–1.59) | 1.55 (1.15–2.11) | 1.34 (1.13–1.59) | 1.75 (1.39–2.20) | 0.51 |
| Serum potassium | 6,996 (49) | 0.98 (0.70–1.37) | 2.35 (1.66–3.33) | 3,204 (76) | 1.23 (0.91–1.66) | 1.72 (1.28–2.31) | 1.11 (0.89–1.39) | 1.96 (1.56–2.45) | 0.33 |

*Landmark analysis at the 2-year ECG in participants alive and free of heart failure at that time. HR per 1-SD change in the marker: Cox model relating the change in the marker (per 1 SD of that change) to subsequent heart failure, adjusted for the baseline value of the marker and for age, sex, Black race, systolic BP, eGFR, prior cardiovascular disease and randomized arm (in ACCORD-BP also the glycemia arm). Markers are in their natural direction (a higher eGFR indicates lower risk). HR per 1-SD change in ECG-Flow-HF, adjusted for the marker: from a model that also contains the baseline value and the change of the comparator. The gain in C statistic from each marker is compared with that from ECG-Flow-HF in Supplementary Table S16. Cardiac MRI measures had too few events for these models. Pooled: fixed-effect inverse-variance meta-analysis; P het, Cochran Q test for the HR per 1-SD change in the marker. — not measured in that trial.*

[a] *SPRINT only; change from baseline to 12 months.*

*AI, artificial intelligence; BP, blood pressure; CI, confidence interval; ECG, electrocardiogram; eGFR, estimated glomerular filtration rate; HF, heart failure; HR, hazard ratio; hs-troponin I, high-sensitivity troponin I; MRI, magnetic resonance imaging; NT-proBNP, N-terminal pro-B-type natriuretic peptide; QTc, corrected QT interval; SD, standard deviation; UACR, urine albumin-to-creatinine ratio.*

**Table S16.** Head-to-head comparison of the change in ECG-Flow-HF with the change in each comparator marker in the same participants (5-year output)

| | SPRINT | | | | | ACCORD-BP | | | | | Pooled | |
|---|---|---|---|---|---|---|---|---|---|---|---|---|
| **Comparator** | **n (HF events)** | **Gain, ECG-Flow-HF** | **Gain, comparator** | **Difference (95% CI)** | **P** | **n (HF events)** | **Gain, ECG-Flow-HF** | **Gain, comparator** | **Difference (95% CI)** | **P** | **Difference (95% CI)** | **P het** |
| **Conventional ECG measures** | | | | | | | | | | | | |
| Cornell voltage | 7,057 (50) | 0.054 | −0.000 | 0.054 (0.012 to 0.100) | 0.021 | 3,237 (78) | 0.027 | −0.001 | 0.028 (0.011 to 0.047) | 0.003 | 0.031 (0.015 to 0.048) | 0.30 |
| Cornell product | 7,057 (50) | 0.053 | −0.001 | 0.054 (0.012 to 0.101) | 0.027 | 3,237 (78) | 0.026 | −0.001 | 0.027 (0.011 to 0.046) | 0.003 | 0.031 (0.014 to 0.048) | 0.31 |
| Sokolow-Lyon voltage | 6,829 (49) | 0.064 | 0.009 | 0.055 (0.001 to 0.108) | 0.046 | — | — | — | — | — | — | — |
| QRS duration | 7,057 (50) | 0.055 | 0.002 | 0.053 (0.009 to 0.100) | 0.030 | 3,239 (78) | 0.028 | −0.001 | 0.030 (0.012 to 0.048) | 0.001 | 0.033 (0.016 to 0.050) | 0.37 |
| Heart rate | 7,057 (50) | 0.055 | 0.013 | 0.042 (0.003 to 0.080) | 0.045 | 3,239 (78) | 0.027 | 0.004 | 0.022 (0.005 to 0.039) | 0.010 | 0.025 (0.009 to 0.041) | 0.39 |
| PR interval | 6,870 (46) | 0.046 | 0.000 | 0.046 (−0.009 to 0.103) | 0.11 | 3,194 (72) | 0.032 | −0.006 | 0.038 (0.019 to 0.058) | <0.001 | 0.039 (0.019 to 0.058) | 0.80 |
| QTc interval | 7,057 (50) | 0.052 | 0.015 | 0.036 (−0.004 to 0.078) | 0.091 | 3,239 (78) | 0.026 | −0.004 | 0.029 (0.012 to 0.047) | 0.001 | 0.030 (0.014 to 0.047) | 0.77 |
| **Blood pressure, clinical risk scores and treatment** | | | | | | | | | | | | |
| Systolic BP | 7,054 (50) | 0.045 | −0.006 | 0.051 (0.004 to 0.110) | 0.064 | 3,235 (78) | 0.031 | −0.002 | 0.033 (0.014 to 0.052) | <0.001 | 0.035 (0.017 to 0.053) | 0.53 |
| Number of BP drug classes | 7,052 (50) | 0.054 | −0.006 | 0.060 (0.009 to 0.112) | 0.020 | 3,238 (78) | 0.029 | −0.009 | 0.038 (0.020 to 0.056) | <0.001 | 0.040 (0.023 to 0.057) | 0.41 |
| PREVENT-HF 10-year risk | 6,950 (49) | 0.056 | −0.007 | 0.063 (0.018 to 0.123) | 0.018 | 3,198 (76) | 0.026 | −0.002 | 0.029 (0.012 to 0.047) | 0.002 | 0.032 (0.015 to 0.049) | 0.22 |
| WATCH-DM score | — | — | — | — | — | 3,196 (76) | 0.021 | 0.000 | 0.021 (0.005 to 0.039) | 0.011 | — | — |
| **Laboratory markers** | | | | | | | | | | | | |
| NT-proBNP (log)[a] | 6,522 (48) | 0.028 | 0.001 | 0.028 (−0.006 to 0.062) | 0.13 | — | — | — | — | — | — | — |
| hs-troponin I (log)[a] | 6,541 (48) | 0.041 | 0.030 | 0.012 (−0.030 to 0.052) | 0.58 | — | — | — | — | — | — | — |
| eGFR | 6,996 (49) | 0.068 | −0.000 | 0.069 (0.030 to 0.116) | 0.005 | 3,200 (76) | 0.026 | −0.001 | 0.027 (0.006 to 0.047) | 0.011 | 0.033 (0.014 to 0.052) | 0.11 |
| UACR (log) | 6,309 (46) | 0.039 | 0.011 | 0.028 (−0.007 to 0.067) | 0.13 | 2,896 (72) | 0.016 | 0.001 | 0.014 (−0.009 to 0.036) | 0.21 | 0.018 (−0.001 to 0.037) | 0.53 |
| Serum potassium | 6,996 (49) | 0.069 | −0.002 | 0.071 (0.035 to 0.120) | 0.001 | 3,204 (76) | 0.023 | 0.001 | 0.023 (0.004 to 0.041) | 0.019 | 0.031 (0.013 to 0.048) | 0.04 |

*Landmark analysis at the 2-year ECG. For each comparator, both markers were evaluated in the same participants (those with the baseline value and the change of both). Gain: increase in the cross-fitted C statistic when the change in a marker is added to a model that contains the baseline values of both markers (ECG-Flow-HF and the comparator) and the covariates (age, sex, Black race, systolic BP, eGFR, prior cardiovascular disease, randomized arm; in ACCORD-BP also the glycemia arm). Difference: gain with ECG-Flow-HF minus gain with the comparator, with a 95% CI and P value from 500 bootstrap resamples; positive values favor ECG-Flow-HF. Pooled: fixed-effect inverse-variance meta-analysis of the differences; P het, Cochran Q test. — not measured in that trial.*

[a] *SPRINT only; change from baseline to 12 months.*

*BP, blood pressure; CI, confidence interval; ECG, electrocardiogram; eGFR, estimated glomerular filtration rate; HF, heart failure; hs-troponin I, high-sensitivity troponin I; NT-proBNP, N-terminal pro-B-type natriuretic peptide; QTc, corrected QT interval; UACR, urine albumin-to-creatinine ratio.*

### Supplementary Figures

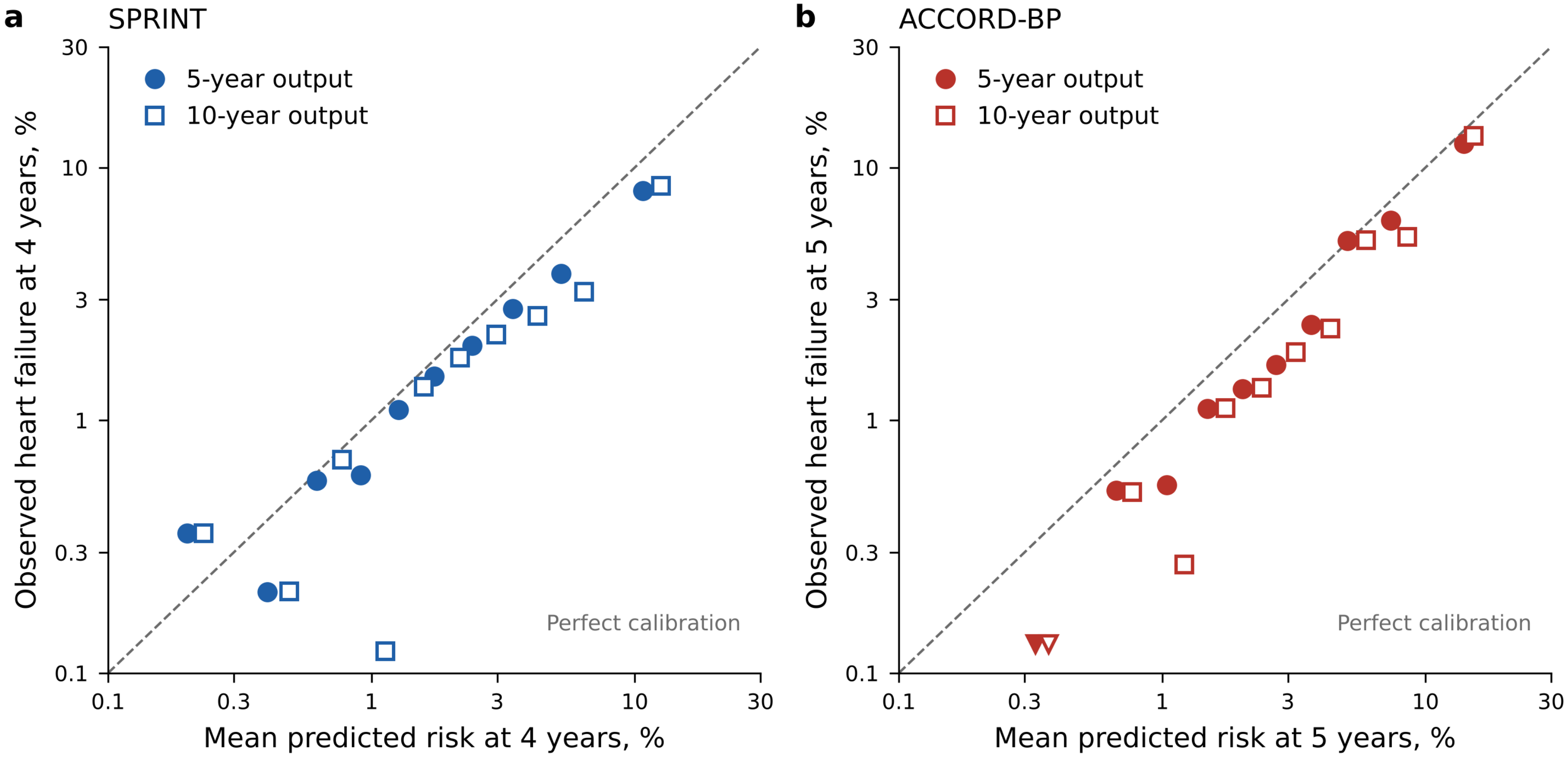

**Figure S1.** Calibration of ECG-Flow-HF predicted risk by tenth of predicted risk in SPRINT (a) and ACCORD-BP (b) Participants with a baseline ECG and no heart failure at baseline were divided into tenths of calibrated predicted risk within each trial. Each point shows the mean predicted risk and the observed cumulative incidence of heart failure (Aalen–Johansen estimator, with death as a competing event) in one tenth, at 4 years in SPRINT and 5 years in ACCORD-BP. Filled circles, 5-year output (main analysis); open squares, 10-year output. Predicted risk was scaled to the evaluation time assuming a constant hazard within the model horizon. The dashed diagonal indicates perfect calibration; points below it indicate that predicted risk exceeded observed risk. Triangles mark tenths in which no event was observed. Both axes are logarithmic. Summary measures are given in Supplementary Table S8. ECG, electrocardiogram.

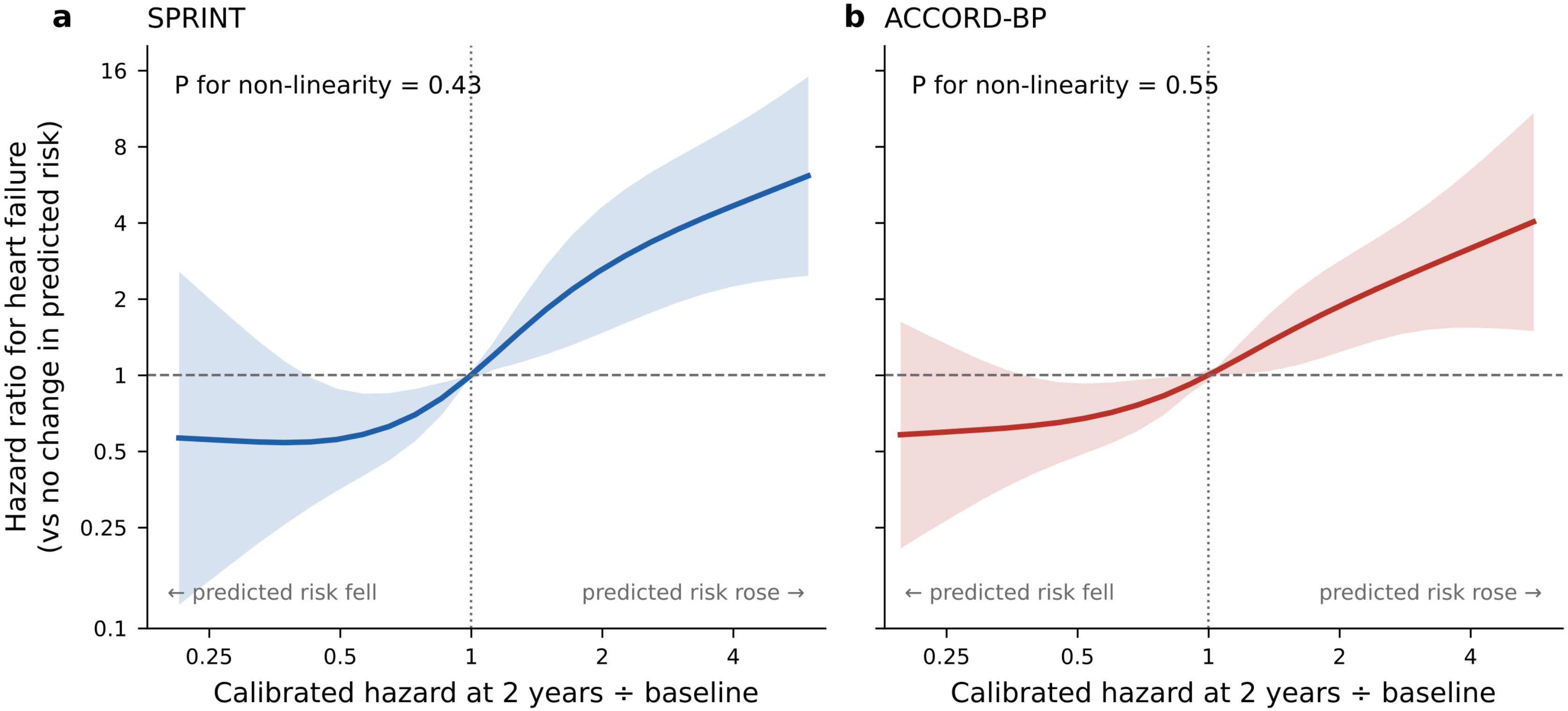

**Figure S2.** Shape of the association between the 2-year change in ECG-Flow-HF predicted risk and subsequent heart failure in SPRINT (a) and ACCORD-BP (b) Landmark analysis at the 2-year ECG in participants alive and free of heart failure (5-year output). The horizontal axis is the ratio of the calibrated hazard at 2 years to that at baseline (values below 1 indicate that predicted risk fell), and the vertical axis is the hazard ratio for subsequent heart failure relative to no change. Curves are from Cox models with a restricted cubic spline (4 knots) of the change in calibrated log-hazard, adjusted for the baseline calibrated log-hazard and for age, sex, Black race, systolic BP, eGFR, prior cardiovascular disease and randomized arm (in ACCORD-BP also the glycemia arm), and are drawn over the central 95% of the observed changes. Shaded bands are 95% confidence intervals. P values test the spline against a linear association. Both axes are logarithmic. BP, blood pressure; ECG, electrocardiogram; eGFR, estimated glomerular filtration rate.
